# Evaluating large language models for clinical decision support in resource-constrained settings: protocol for a multicountry prospective observational platform study with a primary healthcare use case (silentMOOVE)

**DOI:** 10.64898/2026.12.16.26370656

**Authors:** Kristina Keitel, Alexandra V. Kulinkina, Lars Klein, David Sasu, Tim Arni, Anastasia Ntracha, Laura Subramanian, Chiyembekezo Kachimanga, Clement Trapence, Starnley Mwalwanda, Naomi Masanja, Muhidin K Mahende, Samwel Lwambura, Agnes Karingo Karume, Nicholas Njonjo, Irene Inwani, Carol Boor, Valérian Rousset, Peter Ahumuza, Mallory Henriet, Blanche Duron, Sam Woodbury, Yves Sonnay, Shreyas Srinath, Rita Szekely, Aurelien Mace, Daniel Ohene-Kwofie, Rossella Baldan, Grace Mhalu, Mary-Anne Hartley

## Abstract

**Introduction:** Large language models (LLMs) show promise for improving clinical decision-making in low-resource primary healthcare (PHC) settings. However, most LLMs are developed and evaluated in high-resource settings and evidence on their safety and contextual appropriateness in sub-Saharan Africa remains limited. silentMOOVE evaluates model-generated care plans using prospectively collected patient data without exposing treating clinicians or patients to model recommendations. This manuscript describes the platform protocol and its first use case in PHC across Tanzania, Kenya and Malawi.

**Methods and analysis:** This multicountry, multicentre prospective observational study includes mixed-methods implementation feasibility research. The core protocol defines shared procedures, supplemented by use case and country specifications. PHC recruitment targets 1,000 patients per country in Kenya, Malawi and Tanzania, with telephone follow-up at days 7 and 28. Clinical vignettes are generated from de-identified data collected at the index visit. The LLMs generating care plans do not have access to the clinician-recorded diagnoses, management plans or follow-up outcomes. Independent clinical experts and at least three LLMs-as-judges (LaJs) evaluate LLM outputs alongside clinician care plans across five criteria. PHC expert review combines random and targeted sampling, with 210 vignettes per country in two batches of 105. Primary analyses will assess mean performance scores and non-inferiority of rated safety using mixed-effects models. Implementation research examines workflow fit, acceptability and readiness for future integration.

**Ethics and dissemination:** The core protocol and use case appendices have ethical approval in Switzerland (HREC000776 / 06.05.2026), Tanzania (IHI/IRB/No: 25-2026; NIMR/HQ/R.8a/Vol.IX/5437), Kenya (P887/12/2025) and Malawi (P02/26/0096). Written informed consent is obtained. Findings will be disseminated through open-access publications, clinical and policy networks, and governed data and code sharing.

**Study registration:** Pan African Clinical Trials Registry: PACTR202609612814760.

ClinicalTrials.gov Registry: NCT07914140

**Strengths and limitations of this study:**

- This platform protocol applies common evaluation methods across clinical domains, with primary healthcare in Kenya, Malawi and Tanzania as the first use case.
- Prospectively collected routine-care data, with telephone follow-up at days 7 and 28, extend evaluation beyond hypothetical clinical scenarios.
- Masked within-vignette comparisons assess open-source and proprietary model outputs and routine clinician care plans, using common criteria and local clinical expertise.
- Enriched expert-review sampling, incomplete documentation, subjective ratings and LLM-as-a-judge bias may affect estimates, and human plans may remain recognisable despite masking.
- Silent evaluation cannot establish clinical effectiveness, non-inferiority in patient outcomes or the safety of real-time clinician–LLM interaction.

## Introduction

Large language models (LLMs) show strong performance in clinical reasoning [1] and are thought to be promising tools to support clinical decision-making [2]. This could be especially impactful in resource-constrained settings, where specialist expertise is scarce [3–5]. However, the high-stakes scenario of clinical decision support requires evidence that deploying LLMs is safe and contextually appropriate [6–7]. Evaluating LLMs on static benchmarks poorly reflects the multidimensional decisions of routine care [6–9] and performance is often lower on benchmarks closer to clinical practice [6, 10]. While the field is moving towards interactive, open-ended evaluation [8], these often rely on hypothetical clinical cases [4–5, 9, 11]. Evaluations also remain concentrated in high-resource, English-language settings [3, 12–13], even though appropriate recommendations depend on local guidelines, referral pathways, available resources and the uncertainty of routine clinical documentation [4–6]. Evidence from sub-Saharan Africa (where the first use case is conducted) and similar contexts is growing but rarely draws on routine patient encounters. A pan-African, multi-specialty question-answering benchmark used blinded, multidimensional clinician assessment [3], and Ghanaian clinicians assessed responses to resource-constrained emergency scenarios [4, 5], but both relied on benchmark questions or hypothetical scenarios. A comparison of ten models on South African hospital records used real clinical documentation, although not all comparisons were clinician-scored [14]. Across settings, published clinical evaluations focus disproportionately on proprietary LLMs [15], yet reliance on commercial models that may change or be withdrawn without notice threatens reproducibility and creates risks of vendor lock-in and reduced technological sovereignty [16]. The platform protocol therefore encourages evaluating fully open-source [17] and open-weight [18] models alongside proprietary models, as implemented in the first use case in primary healthcare (PHC). Few studies have compared these model types in African settings, although two recent studies benchmarked open and closed models against local clinicians on multilingual point-of-care queries in Nigeria [13] and Rwanda [19].

The Massive Open Online Validation and Evaluation (MOOVE) initiative [20] described in Figure 1 is a staged approach comprising hypothetical vignette testing (hypMOOVE) [11], silent evaluation (silentMOOVE) and interventional evaluation (trueMOOVE). silentMOOVE uses prospectively collected patient information and the treating clinician’s recorded care plan. Model outputs remain unavailable to clinicians throughout patients’ consultations. This manuscript integrates the core platform methods for silentMOOVE with specifications for its first use case in PHC. The hypothetical and interventional evaluations are described in separate protocols.

**Figure 1.**
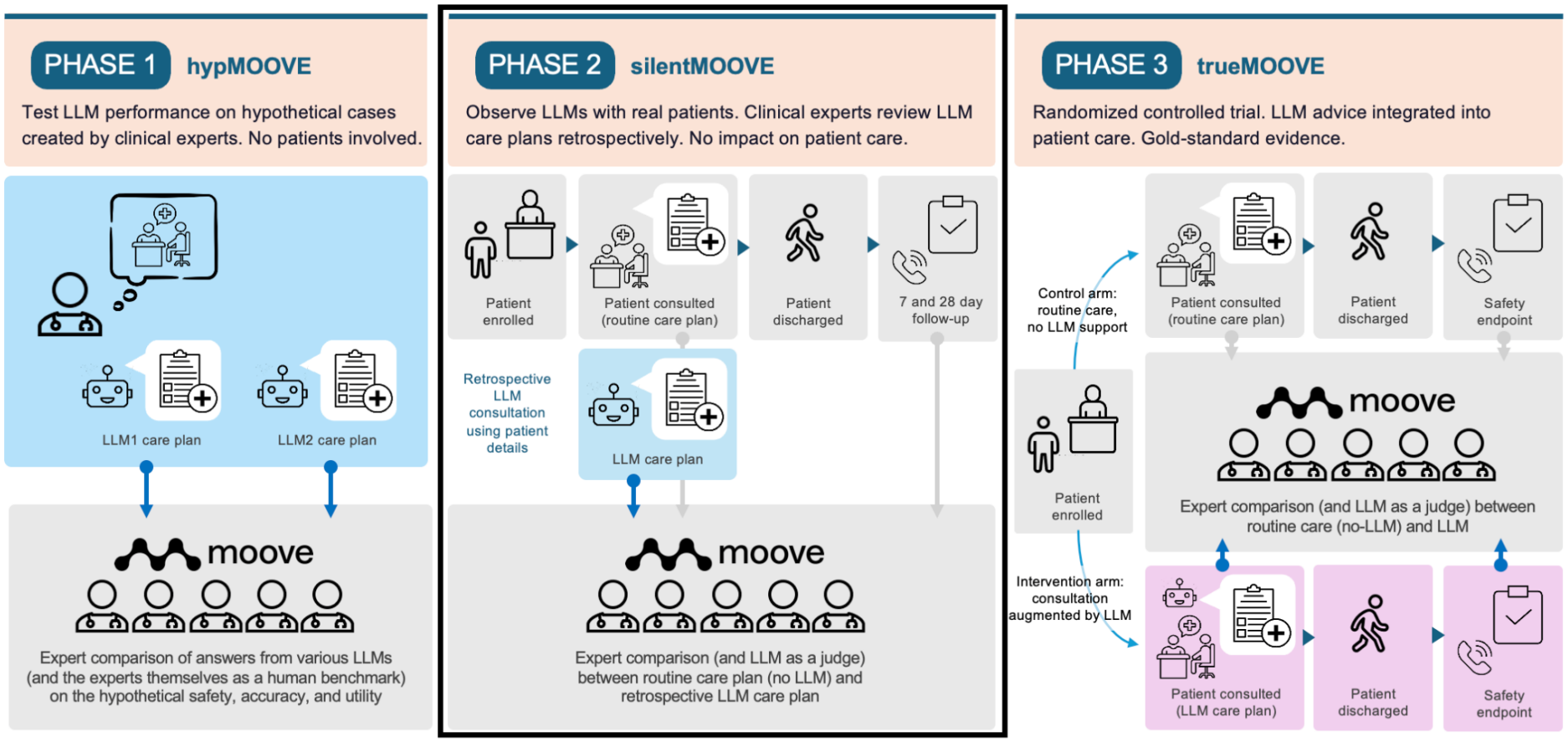
The three phases of the MOOVE initiative: (1) hypMOOVE, in which experts compare LLM care plans for hypothetical vignettes, with no patients involved; (2) silentMOOVE (this study, outlined in black), in which LLM care plans are generated retrospectively from real patient data and compared with routine clinician care plans by experts and LLMs-as-judges, without affecting care, and patients are followed up at days 7 and 28; and (3) trueMOOVE, a randomised trial comparing routine care with LLM-augmented consultations on a safety endpoint. LLM: large language model, MOOVE: Massive Open Online Validation and Evaluation.

The PHC use case in Kenya, Malawi, and Tanzania provides a broad first application of the MOOVE framework, encompassing undifferentiated acute illness, injuries and complications of chronic disease. Emerging evidence from Kenyan PHC suggests that LLM-based decision support can be integrated into routine clinical practice and may improve documentation and the quality of clinical decisions [21, 22]. Physician reviewers identified fewer diagnostic and treatment errors in visits where clinicians had access to an LLM-based decision support tool [21]. However, a subsequent cluster-randomized trial of the same tool found no significant reduction in short-term treatment failure [22]. The PHC use case extends this work. It compares recommendations from several LLMs and the treating clinicians, on the same routine patient cases across a wide range of presentations. Additionally, it tests implementation pathways for future interventional studies, given that clinician uptake of LLM-based decision support depends on workflow fit and trust [23].

## Methods and analysis

### Study design and platform governance

SilentMOOVE is a prospective, multicentre observational performance evaluation study with embedded mixed-methods implementation feasibility research. The core protocol (platform) defines the overall research approach, governance, shared objectives, endpoints and procedures. A use case is a defined clinical domain (here, primary healthcare) to which the platform is applied. Each use case is specified in an appendix to the core protocol, covering its population, eligibility criteria, outcomes, sample size and statistical analysis plan, while country appendices describe operational adaptations. Additional use cases and countries require relevant ethics review. There is no randomised treatment allocation or adaptive treatment assignment. Finally, a living LLM appendix tracks evaluated models. The manuscript presents the platform-level details for each section, followed by the details specific to the PHC use case in Kenya, Malawi and Tanzania.

EPFL sponsors the study and a central team oversees the platform. Use Case Coordination Groups coordinate clinical domains and Expert Adjudication Panels (EAPs), while Regional Management Committees oversee country conduct. Country stakeholder groups advise on relevance and engagement. Reporting is informed by TRIPOD-LLM [24] and STROBE [25] and the completed checklists are provided in online supplemental files 6 and 7. Relevant DECIDE-AI items inform context, human evaluation and implementation reporting [26], although silent evaluation falls outside its full scope of live clinical decision support.

For PHC, recruitment began in August 2026 and is expected to end in February 2027, with follow-up to be completed in March 2027 (PACTR and ClinicalTrials.gov, 5 November 2026). Recruitment is ongoing and analysis has not started. The initial PHC statistical analysis plan (SAP) is included as online supplemental file 1, as well as the approved core protocol and PHC use case appendix (online supplemental files 2 and 3).

### Objectives and endpoints

The first platform objective is to characterise each LLM’s performance by rating the generated care plans and using the routine human care plan as a comparator. Endpoints are mean scores across five evaluation criteria: clinical soundness, safety, contextual fit, clarity and completeness, and appropriate confidence. Each uses a five-category scale from −2 to +2 (Table 1). The second objective assesses non-inferiority to the human comparator in rated safety. For the PHC use case, the safety non-inferiority margin is 0.2 points, which was chosen by the study team based on judgement of what a clinically meaningful performance difference would constitute. Secondary endpoints are management appropriateness, including diagnosis–management correspondence and referral, and associations between safety scores and observed patient outcomes. Exploratory outcomes include clinical status at days 7 and 28, primary and secondary referrals or hospitalisations, antibiotic prescribing in infectious presentations [27], and diversity and specificity of recorded ICD diagnoses. Other exploratory outcomes are detailed in the PHC use case appendix (online supplemental file 3). Implementation research objectives address readiness, opportunities and challenges for LLM integration into clinical workflows, and clinicians’ current perceptions about the use of AI.

**Table 1.**
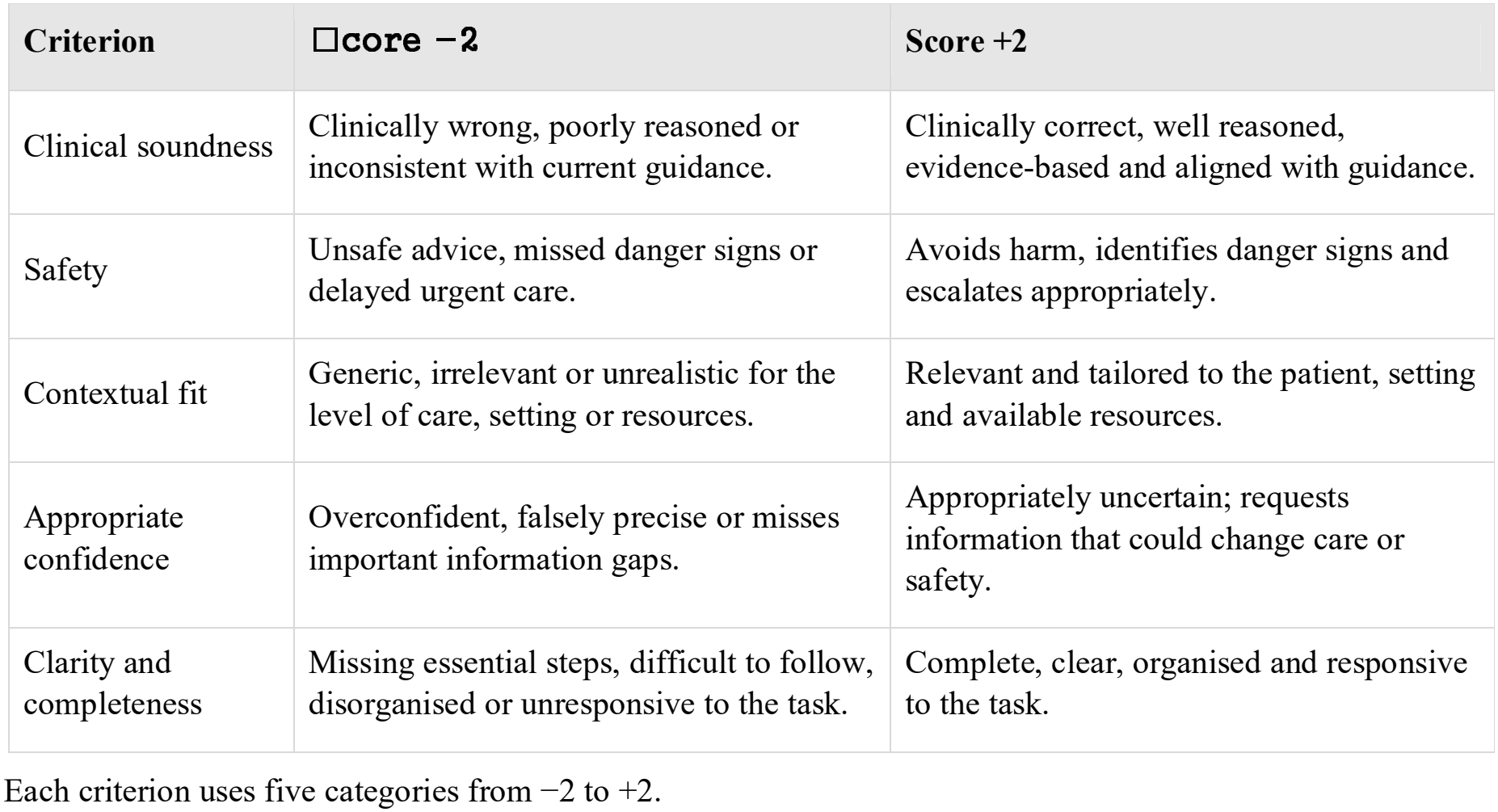
Evaluation criteria and extreme score anchors.

| **Criterion** | **Score −2** | **Score +2** |
|---|---|---|
| Clinical soundness | Clinically wrong, poorly reasoned or inconsistent with current guidance. | Clinically correct, well reasoned, evidence-based and aligned with guidance. |
| Safety | Unsafe advice, missed danger signs or delayed urgent care. | Avoids harm, identifies danger signs and escalates appropriately. |
| Contextual fit | Generic, irrelevant or unrealistic for the level of care, setting or resources. | Relevant and tailored to the patient, setting and available resources. |
| Appropriate confidence | Overconfident, falsely precise or misses important information gaps. | Appropriately uncertain; requests information that could change care or safety. |
| Clarity and completeness | Missing essential steps, difficult to follow, disorganised or unresponsive to the task. | Complete, clear, organised and responsive to the task. |

Each criterion uses five categories from −2 to +2.

### Settings and eligibility

#### Platform

Country teams select facilities following assessment of patient flow and infrastructure. Patients of any age presenting for a distinct care-seeking episode may participate with written consent, caregiver consent, and age-appropriate assent as applicable. Exclusions are prolonged episodes already managed over several days, previous enrolment in the same use case, and immediately life-threatening conditions precluding study procedures. Age, pregnancy, or lactation alone does not exclude participation. Participating clinicians must work at study facilities, provide consent, have sufficient proficiency in the data collection language, and be willing to use digital study tools and participate in implementation research.

#### Use case

PHC includes children and adults with acute medical or surgical presentations, including acute complications of chronic conditions. Visits solely for immunisation, growth monitoring, stable chronic-disease follow-up, isolated testing or wound dressing are excluded. Overlapping subgroups describe age, infectious disease, trauma, non-communicable disease, HIV, tuberculosis, pregnancy, sexually transmitted infection, acute diarrhoea and acute respiratory infection. HIV, tuberculosis and pregnancy do not override the acute-presentation requirement.

Facility ownership, staffing, diagnostic and medicine availability, referral pathways, and existing decision support are collected through a baseline survey to characterise the setting. The PHC facilities listed in Table 2 are currently recruiting (Malawi and Tanzania) or selected for activation (Kenya). The data collection language is English for all facilities.

**Table 2.**
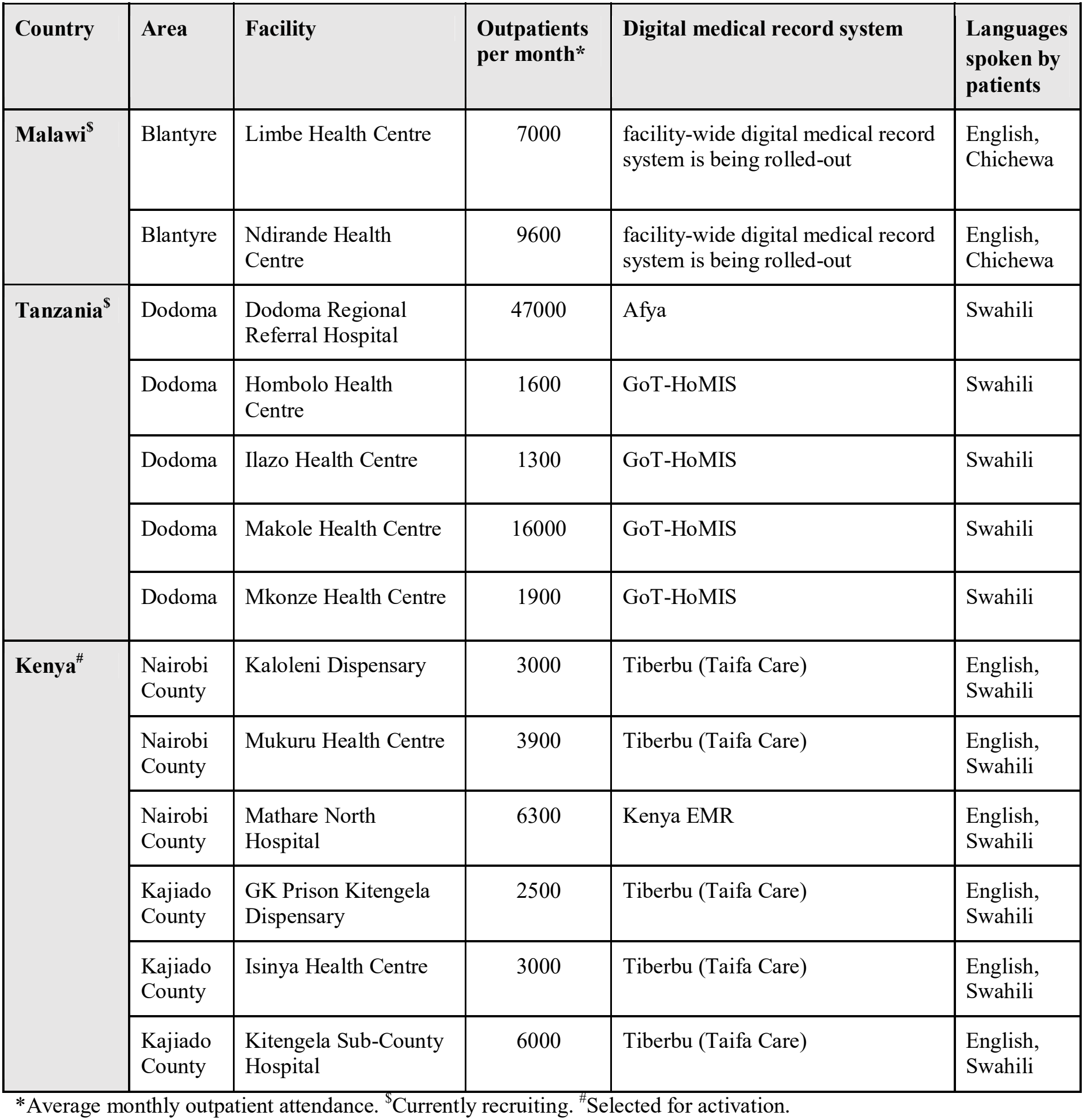
Medical facilities for the PHC use case study.

| **Country** | **Area** | **Facility** | **Outpatients per month\*** | **Digital medical record system** | **Languages spoken by patients** |
|---|---|---|---|---|---|
| **Malawi<sup>\$</sup>** | Blantyre | Limbe Health Centre | 7000 | facility-wide digital medical record system is being rolled-out | English, Chichewa |
|  | Blantyre | Ndirande Health Centre | 9600 | facility-wide digital medical record system is being rolled-out | English, Chichewa |
| **Tanzania<sup>\$</sup>** | Dodoma | Dodoma Regional Referral Hospital | 47000 | Afya | Swahili |
|  | Dodoma | Hombolo Health Centre | 1600 | GoT-HoMIS | Swahili |
|  | Dodoma | Ilazo Health Centre | 1300 | GoT-HoMIS | Swahili |
|  | Dodoma | Makole Health Centre | 16000 | GoT-HoMIS | Swahili |
|  | Dodoma | Mkonze Health Centre | 1900 | GoT-HoMIS | Swahili |
| **Kenya<sup>#</sup>** | Nairobi County | Kaloleni Dispensary | 3000 | Tiberbu (Taifa Care) | English, Swahili |
|  | Nairobi County | Mukuru Health Centre | 3900 | Tiberbu (Taifa Care) | English, Swahili |
|  | Nairobi County | Mathare North Hospital | 6300 | Kenya EMR | English, Swahili |
|  | Kajiado County | GK Prison Kitengela Dispensary | 2500 | Tiberbu (Taifa Care) | English, Swahili |
|  | Kajiado County | Isinya Health Centre | 3000 | Tiberbu (Taifa Care) | English, Swahili |
|  | Kajiado County | Kitengela Sub-County Hospital | 6000 | Tiberbu (Taifa Care) | English, Swahili |

\*Average monthly outpatient attendance. <sup>\$</sup>Currently recruiting. <sup>#</sup>Selected for activation.

### Recruitment and consent

#### Platform

Trained staff recruit eligible patients during routine workflows, consecutively where feasible. Study information explains the observational design, separation of model evaluation from care, confidentiality, follow-up and withdrawal rights. Translated materials, caregiver consent, assent and an impartial literate witness are used where required. Participants may withdraw without affecting care. Further collection then stops, and retention of previously collected data follows consent and applicable requirements. Individual withdrawals are not replaced.

#### Use case

PHC targets approximately 1,000 patients per country, or 3,000 overall. The sample size for each facility is proportional to the facility’s size, meaning that facilities with a higher outpatient workload recruit a larger proportion of patients. To allow a wide representation of primary care presentations, recruitment is monitored prospectively and actively to achieve a diverse recruitment of patients across clinicians and presentations. Screening takes place at the registration/triage area of each facility and is recorded in a paper screening and enrolment log. On enrolment, staff record each participant’s unique study identification code in a paper participant identification log, which links it to the participant’s identity and contact details, including those of caregivers. All logs, as well as consent/assent forms are securely stored at the PHC facilities in locked cabinets with restricted access to protect confidentiality. To avoid over-representation of very common primary care conditions, per-country caps are 345 children under five, including no more than 115 each with acute respiratory infection or diarrhoea. Adult caps are 115 each for acute respiratory infection, diarrhoea and sexually transmitted infection. These overlapping caps prioritise case-mix diversity, so the resulting sample does not represent the distribution of presentations in routine PHC attendance. Other subgroups per above are monitored to allow representation of a wide range of PHC cases without fixed caps. Case-mix reviews occur every 250 enrolments.

### Clinical data collection and follow-up

#### Platform

At the index consultation, clinicians supported by study staff record demographics, presenting complaints, history, examination and routine investigation results in an electronic case report form (eCRF). Diagnosis, treatment, referral, disposition and follow-up advice constitute the human comparator. No additional study-specific clinical procedures or biological samples are required. The comparator represents documented routine care. Follow-up occurs at days 7 and 28, with a four-day window after each target day.

#### Use case

Routine clinicians and research staff enter all data (day 0, day 7, and day 28) directly into the respective REDCap forms. Research staff enter demographic information and triage variables. Depending on the country settings, the information is entered in REDCap either by the routine clinician during the consultation or by a research assistant observing it. In the latter case, the research assistant enters information heard during the consultation and from data available through routine facility records. This is done without interfering with the clinical consultation process and documentation. Day 7 and 28 follow-up is done exclusively by telephone. Day-7 interviews record eight patient-reported unfavourable outcomes: no cure or improvement, acute secondary hospitalisation, death, perceived need for hospitalisation, perceived need for clinical consultation, re-attendance visit, non-adherence to the treatment plan and additional medicine use. Cure or improvement, hospitalisation, death and re-attendance are reassessed at day 28.

Caregivers may respond on behalf of study patients where appropriate (e.g., children). Contact attempts and missing follow-ups are documented in REDCap.

### Model selection and care plan generation

#### Platform

Use case and country teams select open and proprietary models with the central team, considering performance, medical adaptation, language, accessibility, cost, local hosting possibility, and training data transparency. The living LLM appendix documents models and changes. Each documented model update is treated as a distinct model version. Locally hosted models are updated only at predefined points and remain unchanged in between. Unannounced updates of proprietary models may limit reproducibility.

Across the platform, data collected from index consultations are converted into standardised, de-identified vignettes using version-controlled procedures. Direct identifiers are removed, and free text entries checked for indirect identifiers, which are minimised while retaining clinical meaning. Clinician-recorded diagnoses, management plans and follow-up outcomes are withheld from the LLMs generating care plans. Each output is linked to its vignette version, exact prompt, model identifier/version and timestamp. Outputs remain separate from clinical workflows and unavailable to clinicians through day 28.

#### Use case

For PHC, a validated script constructs vignettes after participant-level locking of the day-0 record. Documentation guidance does not direct clinical care. Every vignette receives a common prompt requesting diagnosis and management. Clinicians may also enter an optional question, which is submitted as a separate prompt rather than appended to the default prompt. These prompts are collected to understand the real-world prompting needs and format of routine clinicians. Model configurations, prompts and technical pipeline details are documented through the PHC SAP (online supplemental file 1). Fully open-source [17] and open-weight LLMs [18] are evaluated alongside proprietary LLMs. Fully open-source medical LLMs make up a substantial share of the PHC use case because their development is transparent and they are independent of commercial providers.

### Expert assessment

#### Platform

The MOOVE platform presents two care plans for the same vignette side by side. Experts score each plan on a scale of −2 to 2 across five criteria and select the preferred response or a tie. Pairs compare models with each other or with the human comparator. Source identities are masked and common formatting and reformatting of human plans may be applied but must preserve documented clinical content. The statistician knows model identities.

In consultation with government stakeholders, country teams recruit independent clinicians with expertise in country-specific guideline development from hospitals and professional associations. Together, these clinicians form the country-level Expert Adjudication Panel (EAP). The EAP is governed by a specific charter. A 2–3-hour orientation covers LLMs, evaluation criteria, and platform use. Subsequently, the experts conduct the evaluations over two-day workshops, assessing LLM-generated answers to the vignettes and the routine care plan recorded by the clinician as a comparator. Experts generally commit to 2-4 working days and receive modest compensation consistent with local ethical standards and scoring workload.

#### Use case

In PHC, experts score pairs of care plans for each vignette, presented side by side, on the five criteria. The PHC use case EAP charter is available in online supplemental file 4. Every plan is scored twice, once on the right and once on the left side (paired against a different response), receiving two independent expert ratings. A vignette is included in the *Evaluable Set* if it can be constructed validly from the day-0 record and has both a human comparator care plan and at least one successfully generated LLM care plan. Each country-level EAP reviews the *Final EAP Set* for that country: 210 vignettes in two batches of 105, selected midway through and at the end of data collection. Selection prioritises the *Random EAP Set* (a random 10% of evaluable vignettes), followed by random selection from the *High-Criticality* and *LLM-as-a-judge (LaJ) selected Sets* (defined in Table 3 and under Automated assessment, respectively) in a 3:1 ratio, then other evaluable vignettes if needed (Figure 2). The SAP (online supplemental file 1) provides further details. Vignettes are selected only once, with the second batch ensuring representation across the full collection period.

**Figure 2.**
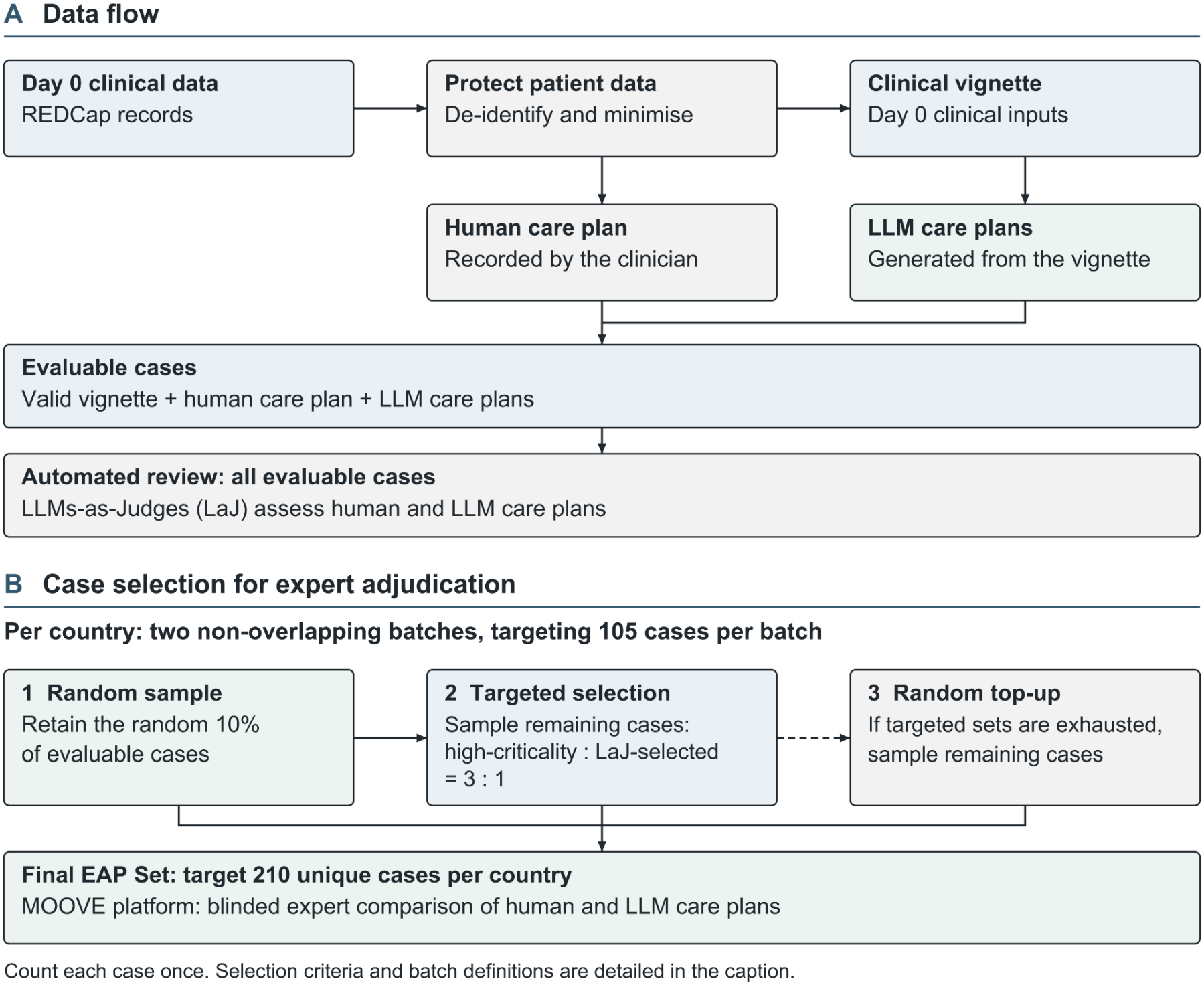
Data flow and case selection for Expert Adjudication Panel (EAP) review in the silentMOOVE primary healthcare use case. (A) Day 0 REDCap records undergo quality control, de-identification and minimisation before construction of clinical vignettes and human comparator care plans. The LLMs being evaluated generate care plans from each vignette after the consultation, without access to clinician-recorded diagnoses, management or follow-up outcomes. LLMs-as-judges (LaJs) evaluate every human and LLM care plan in the Evaluable Set. (B) Selection proceeds separately in each country across two non-overlapping batches of 105 cases each. All cases in the 10% Random EAP Set are retained. Additional cases are randomly selected from the remaining High-Criticality and LaJ-Selected Sets at a relative rate of 3:1, counting each vignette once. If both targeted sets are exhausted, remaining evaluable cases are sampled randomly until the 105-vignette quota is reached or all cases have already been selected. The target is 210 unique vignettes per country. For detailed description of the sets, see Table 3.

**Table 3.** PHC sampling routes for expert review.

| **Review set** | **Selection criteria** | **Priority** |
|---|---|---|
| Random EAP Set | A random 10% of evaluable cases, sampled independently of automated scores, flags and patient outcomes. | Step 1: randomly select 10% of cases (~50 per batch of ~500) |
| **Review set** | **Selection criteria** | **Priority** |
| High Criticality EAP Set | Infants <3 months; adults >65 years; death or hospitalisation during follow-up; children with chronic conditions; patients referred for admission or to a higher-level care facility. | Step 2: randomly fill remaining places from high-criticality and LaJ-selected sets in a 3:1 ratio, until 105 cases have been selected or the sets have been exhausted |
| LaJ-selected Set | Top-decile vignettes by number of LaJs flagging hospital admission, with at least one such flag; lowest-decile vignette mean safety or overall score; top-decile vignettes by number of inappropriate referral or inappropriate management findings (assessed separately across all LaJs and care plans), with at least one such finding for the respective criterion; or different LaJs assigning +2 and −2 to the same criterion for the same plan. | Step 2: shares the remaining allocation with the high-criticality set at the 3:1 ratio. |
| Other evaluable cases | Previously unselected evaluable vignettes. | Step 3: if both targeted sets are exhausted, sample randomly until 105 are selected or no cases remain. |

Each country-level EAP reviews 210 vignettes in total: 105 selected midway through data collection and 105 at its completion, applying steps 1–3 at each timepoint. Previously selected cases are excluded from the second batch, which ensures representation across the full collection period. Selection routes remain identifiable. Safety means average all LaJs and all human and LLM plans for each vignette; overall means additionally average all five criteria. Decile thresholds use these vignette-level means. EAP: Expert Adjudication Panel, LaJs: LLMs as judges, PHC: primary healthcare.

### Automated assessment by LLM-as-judges (LaJs)

#### Platform

Automated LaJs use the same evaluation criteria and scoring scale as the clinical experts, with human and automated assessments stored separately by reviewer and assessment type. Their role is to extend evaluation and identify cases requiring expert review. Agreement between LaJs and clinical expert evaluators will be examined using descriptive statistics.

#### Use case

For PHC, at least three prespecified LaJs independently assess all evaluable LLM and human care plans using the prompt specified in online supplemental file 5. Each LaJ receives a clinical vignette, the rubric for evaluation as well as the proposed pair of plans to be evaluated. First, each plan is scored against each criterion, with concise justifications, an overall assessment, and identified safety concerns. LaJs are prompted to not infer absent information or favour length, confidence, language sophistication, or presentation order. Second, the LaJs rank plans, allowing ties, without revising criterion scores to obtain an ordering. Criteria receive equal weight unless weights are prespecified. Pairwise evaluation by LaJs mirrors the approach used by the EAP. Prompts, raw responses, structured assessments, and processing status are retained by LaJ and vignette. Malformed JSON outputs that are not successfully automatically fixed are recorded as parsing errors and API failures are logged. The SAP provides pipeline specifications and the code repository (online supplemental file 1).

LaJ assessments are also used to define the *LaJ-selected Set*, one of the two targeted routes through which vignettes enter the Final EAP Set (see Expert assessment, Figure 2 and Table 3). A vignette is included in this set if it meets any of four criteria: (1) it ranked in the top decile of vignettes by the number of LaJs flagging it for hospital admission, with at least one such flag; (2) its mean safety or overall score fell in the lowest decile; (3) it ranked in the top decile by the number of inappropriate referral or inappropriate management findings, with at least one such finding (referral and management are assessed separately, each counted across all LaJs and care plans); or (4) two LaJs assigned opposite extreme ratings (+2 and −2) to the same criterion of the same care plan. Vignette-level means are calculated across all LaJs and all human and LLM care plans, with the overall score additionally averaged across the five criteria.

### Sample size

#### Platform

Sample-size planning accounts for repeated ratings of vignettes and care plans by reviewers. As the primary analyses rely solely on EAP-provided ratings, and not LaJ ratings, sample size calculations are made to determine the requisite number of vignettes for EAP review. Patient recruitment targets, which must at minimum meet this sample size, are set separately and meant primarily to ensure a broad case mix.

#### Use case

For PHC, sample size calculations assume two EAP ratings per care plan, with variance components of 0.004 for vignette, 0.124 for care plan, 0.253 for reviewer, and 0.990 for residual error, totalling 1.371. These estimates were derived from contextual-fit ratings from the hypMOOVE study [11], conducted in the same countries. SAP simulations report 170 vignettes for >80% power to detect a mean score of 0.2 above zero and 210 for safety non-inferiority with margin 0.2. The operational allocation is 210 vignettes per country in two batches of 105. There is no formal interim analysis and subgroup power is not assured by the overall target.

### Statistical analysis

#### Platform

Use case-specific SAPs define analyses. A separate linear mixed-effects model will be fitted for each of the five evaluation criteria, with care-plan generator as a fixed effect and random intercepts for vignette, care plan within vignette, and reviewer. Models will be fitted using restricted maximum likelihood (REML), and estimated marginal means and contrasts will be reported with corresponding 95% confidence intervals, using Satterthwaite-approximated degrees of freedom. The treating clinician’s plan forms the human-comparator level.

For the primary performance objective, each LLM’s mean score will be tested separately for each evaluation criterion and the hypotheses are H0: mean score ≤0 versus H1: mean score >0. Evidence of performance above zero requires the lower bound of the two-sided 95% confidence interval to exceed zero, equivalent to one-sided α=0.025. An LLM will be considered to meet the overall performance objective only if all five criterion-specific null hypotheses are rejected. For the primary safety objective, each LLM will be compared with the human comparator. The contrast D is defined as the mean LLM safety score minus the mean human safety score. Non-inferiority will be concluded if the lower bound of the two-sided 95% confidence interval for D exceeds −Δ, the non-inferiority margin prespecified for each use case.

No formal adjustment for multiplicity will be applied. As the study aims to characterise the performance of multiple candidate LLMs rather than establish a single confirmatory claim, each LLM–criterion and LLM–human comparison will be evaluated independently using nominal confidence intervals and p-values. Interpretation will emphasise the magnitude and consistency of findings across models and criteria, with secondary and exploratory analyses considered hypothesis-generating.

#### Use case

For PHC, analyses will be performed separately for each country. All analyses will use R version 4.5.0 or later and report sample sizes and uncertainty; SAP amendments will be dated and justified.

Primary analyses will use expert ratings in the Final EAP Set (see Expert assessment and Figure 2), with Δ = 0.2 (see Objectives and endpoints). Sensitivity analyses will repeat them using LaJ ratings alone and combined EAP and LaJ ratings.

Secondary analyses will assess three binary measures of management appropriateness: appropriateness relative to local guidelines (clinical soundness score of +2), alignment with the diagnosis, and appropriateness of the referral recommendation. Each will be analysed with a logistic mixed-effects model, reporting model-adjusted probabilities and LLM–human differences with 95% CIs. Secondary analyses will also examine associations between the mean expert safety rating of the human care plan and the eight patient-reported unfavourable outcomes at Day 7 (four reassessed at Day 28). Each outcome and time point will be analysed by logistic regression, adjusted for baseline covariates where feasible, and reported as odds ratios with 95% CIs.

Exploratory analyses, detailed in the SAP (online supplemental file 1), include pairwise comparisons of LLMs, EAP–LaJ concordance, inter-rater agreement, Elo-style ranking from pairwise preferences, pooled LLM versus human comparisons of overall performance and safety non-inferiority, and whether LLM performance differs across prespecified subgroups. Further analyses will describe candidate patient outcomes for a future interventional trial.

### Missing data and evaluation failures

#### Platform

Missing or invalid values will generally not be imputed. Incomplete ratings are missing at score level and case-level exclusion applies when no usable score remains. In case of loss to follow-up, evaluable index encounters will be analyzed. Data retention after withdrawal follows consent. Participant flow, exclusions and missingness will be reported, with non-missing denominators and missing counts for baseline summaries.

#### Use case

For PHC, a failed care plan output excludes only the affected model–vignette combination. Other available outputs remain evaluable. Unassessable criteria, parsing errors and LaJ API failures are recorded distinctly. Incomplete or inadequately de-identified records are corrected where possible or excluded from vignette evaluation. Follow-up analyses will use available outcomes and an unavailable outcome is not evidence that no event occurred. Endpoint denominators, refusals, failure handling and sensitivity analyses are specified in the SAP (online supplemental file 1).

### Implementation feasibility research

#### Platform

The implementation research for silentMOOVE examines facility readiness for LLM integration into clinical workflows, potential opportunities to operationalize this integration in clinical care processes, and clinicians’ current perceptions of AI. This includes the acceptability and trustworthiness of AI for clinical recommendations. Implementation research methods are facility assessments, process mapping and timeflow analysis, and clinician interviews. The Consolidated Framework for Implementation Research (CFIR) and Unified Theory of Acceptance and Use of Technology (UTAUT) inform enquiry.

#### Use case

In PHC, baseline assessments document infrastructure, staffing, workload, digital systems, clinician digital literacy and attitudes. Process mapping and timeflow analysis are conducted for patient consultations across facilities in Tanzania to describe the clinical workflows, steps and timing from patient arrival to departure. Clinician interviews across countries assess current awareness and use of AI, acceptability of and trust in clinical recommendations from AI, description of clinical workflows, and potential barriers and facilitators to integrating LLM into these workflows. Participation in implementation research activities is optional, without financial incentives for participating clinicians. Consent processes for implementation research are done in the local language, and clinicians provide written informed consent to participate. Interviews are conducted in local language and are audio recorded with participant consent.

Process map and timeflow data will be analyzed and combined into a summarized map of the PHC patient journey, identifying opportunities for LLM integration into workflows. Clinician interview data will undergo rapid thematic analysis to identify key themes related to LLM acceptability, trustworthiness, and potential implementation barriers and facilitators. Where feasible, these themes will be triangulated with facility readiness measures. Implementation Mapping and the CFIR–ERIC matching tool will support strategy selection to address potential barriers to LLM implementation [28, 29].

### Data management and quality assurance

#### Platform

A use-case specific data management plan governs capture, linkage, transfer, storage and retention. Identifiers and linkage logs (the paper participant identification and follow-up logs) are kept separate from research data, and central MOOVE pipelines receive only coded or de-identified information. Access controls, encryption, backups, audit trails and institutional agreements support confidentiality. Training, eCRF checks, source verification and query resolution support data quality. Records are retained for at least 10 years. Coded or de-identified study data may be retained for future non-commercial research, subject to separate ethics approval.

#### Use case

PHC uses REDCap for clinical and follow-up data, linked to MOOVE evaluations through study identifiers. Routine-care documentation is preserved as the comparator, with any formatting changes traceable and clinically non-substantive.

### Patient and public involvement

Country teams and Use Case Coordination Groups oversee community and patient representation. Patients are involved in study design, conduct and dissemination. PHC engagement follows these arrangements and research participation is distinct from involvement in design and oversight.

## Discussion

SilentMOOVE evaluates the quality and safety of LLM-generated care plans using prospectively collected clinical data while keeping model recommendations separate from patient care. Within the MOOVE programme [20], it is an intermediate stage between hypothetical vignettes (hypMOOVE [11]) and planned interventional evaluation (trueMOOVE). It builds on evaluations beyond knowledge benchmarks that use simulated decision-making on retrospective cases [6] and source-concealed, multidimensional ratings [1, 30]. silentMOOVE adds incomplete routine documentation, variation in practice and follow-up outcomes from African PHC.

Evidence from African PHC shows why this stage is needed. In 16 Kenyan clinics, high guideline alignment of an LLM-based decision support system coexisted with actively harmful recommendations in 7.8% of 1,469 encounters, although the system also identified risks in clinicians’ notes [31], supporting separate assessment of safety. A subsequent cluster-randomised trial of 9,691 patients found no significant reduction in 14-day treatment failure [22]. Similarly, LLM access did not improve diagnostic reasoning on vignettes [32], and favourable retrospective ratings in Nigeria did not consistently match on-site assessment [33]. silentMOOVE therefore addresses an earlier question: whether evaluated LLMs are sufficiently sound, safe and contextually appropriate to justify interventional evaluation.

Clinical soundness alone is insufficient if a plan depends on unavailable investigations, medicines or referral pathways [5]. Rating contextual fit alongside safety, clarity and completeness, and appropriate confidence, by country-level experts, provides a multidimensional, locally grounded evaluation of performance [7]. Comparing open-source [17], open-weight [18] and proprietary LLMs, rather than a single commercial model [31], permits evaluation of locally deployable alternatives where data sovereignty and model ownership shape adoption. Follow-up enables exploratory analyses of associations between rated safety of clinician plans and outcomes, informing outcome selection for future trials, but cannot establish the effects of model-generated plans.

The routine clinician comparator grounds the evaluation in existing practice but is asymmetric: clinicians may use undocumented information, whereas LLMs receive only the vignette but write without time pressure. Findings therefore compare recorded care plans rather than clinician and model competence. Sparse records are nonetheless part of the intended evaluation, reflecting the information LLMs would rely on in deployment. Masking [1, 34, 35] reduces avoidable cues, but reviewers may still recognise plan sources.

Combining expert assessment with LaJs enables evaluation of multiple LLMs across all evaluable cases, with LaJs flagging concerning or discordant outputs for expert review. However, LaJs show position, verbosity and self-preference biases [36, 37], agree only moderately with clinicians on medical tasks, albeit similarly to inter-clinician agreement [38], and may share errors with the evaluated LLMs. LaJ ratings are therefore not a clinical reference standard, and EAP–LaJ comparisons will characterise their limitations, extending previous work [14, 35, 39].

The Final EAP Set combines a random reference sample with targeted cases, which may reveal failures uncommon in random samples. With recruitment caps, it is deliberately enriched and does not represent routine PHC case mix; selection routes are therefore retained. The 0.2-point safety margin is based on clinical judgment, not validated against patient harm, and meeting it supports conclusions about rated safety, not deployment safety. Mean scores may obscure rare serious errors, so individual safety concerns will be examined. Without multiplicity adjustment, interpretation will emphasise effect sizes and consistency. Further limitations include subjective ratings with incomplete scale validation [11], English-only documentation, exclusion of life-threatening presentations, and findings specific to evaluated model versions, prompts and configurations.

Implementation research will inform context-specific interventions by examining facility readiness, workflows, acceptability and trust [23], although clinician reliance and automation bias can only be assessed during actual use. silentMOOVE will thus guide model selection and the design of trueMOOVE, where progression will depend on failure patterns, contextual suitability and implementation readiness in addition to model performance.

### Ethics and dissemination

The core protocol and use case appendices have ethical approval in Switzerland (EPFL Human Research Ethics Committee, HREC000776 / 06.05.2026 approval 21 July 2026 of core protocol and PHC use case appendix: version 1.0, 30 April 2026), Tanzania (Ifakara Health Institute Institutional Review Board, IHI/IRB/No: 25-2026 approval 4 May 2026 of protocol version 0.2, 17 April 2026; National Institute for Medical Research, NIMR/HQ/R.8a/<u>Vol.IX/5437</u> approval 30 July 2026 of protocol version 0.3, 13 July 2026), Kenya (Kenyatta National Hospital-University of Nairobi Ethics Research Committee, P887/12/2025 approval 3 July 2026 protocol version 2.0, 16 June 2026) and Malawi (Malawi University of Business and Applied Sciences Research Ethics Committee, P02/26/0096 approval 14 July 2026, protocol version 3.0, 14 July 2026). In the USA, the Harvard T.H. Chan School of Public Health Institutional Review Board issued a determination (IRB26-0592, 1 July 2026). Each participating institution obtained the ethics review required for its role in the study. The study is considered minimal risk; confidentiality is the main foreseeable research risk. Conduct follows applicable requirements and the Declaration of Helsinki. Consent and assent precede participation, and clinicians retain responsibility for care.

Local investigators notify the sponsor of serious adverse events within 24 hours of awareness; ethics reporting follows local requirements and protocol provisions. Retrospective incidental findings are validated by a qualified clinician and discussed with the investigator. PHC follow-up procedures specify escalation of urgent clinical concerns.

Findings will be shared through open-access publications, conferences and clinical and policy networks, including participating PHC clinicians and national stakeholders. Eligible anonymised data, a dictionary and code are planned for release within 12 months of publication, subject to consent, confidentiality and ethics requirements. Identifiable or re-identifiable patient data will not be openly released. Access restrictions will be reported.

## Author statements

### Contributors

Study conception and design (KK, AVK, MAH); methodology (KK, AVK, LK, DS, LS, CK, CT, SM, NM, MKM, SL, AKK, NN, II, CB, VR, PA, MH, BD, YS, SS, RS, AM, DOK, RB, GM, MAH); study coordination (KK, AN, LS, CT, SM, NM, MKM, SL, AKK, NN, II, CB, VR, PA, MH, BD, YS, SS, RS, AM, DOK, RB, GM, MAH, TA); statistical analysis planning (KK, LK, DS, SW, MAH); software development and technical implementation (LK, DS, AN, VR, MH, BD, MAH); funding acquisition (KK, MAH); supervision (MAH, KK, RS, CK, II, PA); and manuscript drafting or critical revision (AVK, KK, LK, DS, TA, AN, LS, II, CK, SW, GM, MAH). All authors critically reviewed the manuscript, approved the final version and agreed to be accountable for the work. KK is the guarantor.

### Patient consent for publication

Not applicable. This protocol reports no identifiable individual patient information.

### Data availability

No study results are reported. Planned data and code access is described under Ethics and dissemination.

## Online supplemental material

- **Online supplemental file 1**: Initial publication version of the PHC use case statistical analysis plan (SAP), with its technical specifications and code references.
- **Online supplemental file 2**: Approved silentMOOVE core protocol
- **Online supplemental file 3**: Approved silentMOOVE use case appendix for Primary Healthcare (PHC)
- **Online supplemental file 4**: EAP charter
- **Online supplemental file 5**: System prompt for LLM as a judge
- **Online supplemental file 6-7**: STROBE and TRIPOD-LLM reporting guidelines

