## Supplemental File 3 for "Evaluating large language models for clinical decision support in resource-constrained settings: protocol for a multicountry prospective observational platform study with a primary healthcare use case (silentMOOVE)"

**MOOVE: Massive Online Open Validation and Evaluation of Large Medical Language Models for Resource-Constrained Settings** — *A study of contextual awareness, safety, and accuracy*

---

### SilentMOOVE

#### Use Case Appendix: Primary Healthcare (PHC)

**Core Protocol Version:** **1.0, 30 April 2026**

**Use Case Appendix Version:** **1.0, 30 April 2026**

### SIGNATURE PAGE

| | |
|---|---|
| Project Title | MOOVE: Massive Online Open Validation and Evaluation of Large Language Models for Resource-Constrained Settings — A study of contextual awareness, safety, and accuracy |

The project leader at the Sponsor’s institution and the local Principal Investigator at the local center/site have approved the UCA version 1.0 dated 10.04.2026 and confirm hereby to conduct the project according to the protocol/UCA, good clinical practice, the local applicable regulatory requirements, the current version of the World Medical Association Declaration of Helsinki and the principles and procedures for integrity in scientific research involving human beings.

**Project leader (Sponsor’s Institution)**

Sponsor:
Laboratory for Intelligent Global Health and Humanitarian Response Technologies (LiGHT)
École Polytechnique Fédérale de Lausanne (EPFL)
**EPFL IC IINFCOM LIGHT**
INF 330 (Bâtiment INF), Station 14, 1015, Lausanne
https://www.epfl.ch/en/
+41 21 693 08 28
mary-anne.hartley@epfl.ch

Name: Prof. Mary-Anne Hartley

Date: ______________________ Signature: ______________________

**Local Principal Investigator at local center/site:**

Site *[name and address of site]*

Name of local project leader: ______________________

Date: ______________________ Signature: ______________________

### GLOSSARY OF ABBREVATIONS

AI – Artificial Intelligence
ART – Antiretroviral Therapy
CDSS – Clinical Decision Support System
CFIR – Consolidated Framework for Implementation Research
CHAM – Christian Health Association of Malawi
EAP – Expert Adjudication Panel
eCRF – Electronic Case Report Form
EMR – Electronic Medical Record
EPFL – École Polytechnique Fédérale de Lausanne
FGD – Focus Group Discussion
GOTHOMIS – Government of Tanzania Health Operation Management Information System
HIV – Human Immunodeficiency Virus
ICD-10 – International Classification of Diseases, 10th Revision
LaJ – LLMs-as-Judges
LiGHT – Laboratory for Intelligent Global Health and Humanitarian Response Technologies
LMIC – Low- and Middle-Income Country
LLM – Large Language Model
MOOVE – Massive Online Open Validation and Evaluation
MSTG – Malawi Standard Treatment Guidelines
NCD – Non-Communicable Disease
OPD – Outpatient Department
PHC – Primary Healthcare
SAP – Statistical Analysis Plan
STD – Sexually Transmitted Disease
TB – Tuberculosis
UCA – Use Case Appendix
UTAUT – Unified Theory of Acceptance and Use of Technology

### 0. Preamble

This Use Case Appendix is a complementary document to the SilentMOOVE core protocol. It provides additional or supplementary information that is specific to this use case and should be read together with the SilentMOOVE core protocol.

The structure of this document mirrors the structure of the core protocol (including section numbering).

- If a section or subsection is absent from this document, it means that the corresponding section in the core protocol fully applies to this UCA without any additional information.
- If a section or subsection is present in this document, it means that, for this use case, the core protocol is supplemented by the information provided in that section or subsection.
- If a new subsection is present is this documet, it means that, for this use case, the corresponding section of the core protocol is supplemented by the information provided in that subsection.

### 3. Use-Case Specific Background and Rationale

**PHC Use Case Definition:** This use case aims to test LLMs deployable at the point-of-care as clinical decision support aids in outpatient consultations in the primary healthcare (PHC) setting. It may be implemented in multiple low- and middle-income countries (LMICs).

**PHC Use Case Background and Rationale:** In outpatient PHC settings in LMICs, quality of care is often affected by multiple health systems challenges. One significant challenge is the limited training and supervision of frontline healthcare workers, particularly in rural or resource-constrained settings. Many primary care providers in these settings are medical officers or nurses with minimal formal medical training (Das et al., 2016). They often have to navigate multiple clinical guidelines which may conflict or overlap, leading to confusion and inconsistent care delivery (Rowe et al., 2018). Primary care providers’ ability to adhere to clinical guidelines/protocols is also affected by lack of time (due to high patient volume), lack of supervision, and limited access to diagnostic tools. These factors contribute to diagnostic errors and inappropriate treatment, particularly overprescription of antibiotics, which exacerbates antimicrobial resistance and contributes to poor patient outcomes (Yokley & Glennerster, 2022; O'Neill, 2016).

To address these challenges, knowledge-based clinical decision support systems (CDSS) have been developed to provide point-of-care guidance and promote adherence to evidence-based protocols. These systems can standardize care by using patient inputs to offer tailored recommendations that improve diagnostic accuracy and appropriateness of treatment (Peiris et al., 2014). However, traditional rule-based CDSS face significant limitations in primary care outpatient settings where case presentations are diverse, often complex, and influenced by a range of contextual factors. Manually encoding and updating all relevant clinical guidelines to handle such variability is labor-intensive and difficult to scale, especially in settings where guidelines change frequently or are poorly harmonized.

Recent advances in LLMs offer a promising new direction for supporting primary care clinicians in decision-making. These models can synthesize vast amounts of clinical knowledge and respond flexibly to patient descriptions, providing adaptive support even when formalized guidelines fall short. By enabling primary care providers to input patient narratives and receive evidence-informed guidance, LLMs have the potential to bridge gaps in expertise and support adherence to clinical guidelines in LMIC outpatient settings (Singhal et al., 2023; Johnson et al., 2024). PHC settings hold a lot of promise for LLMs to make a difference in the health of populations for the following reasons:

Relevance to LMICs and potential for impact: Acute conditions seen in PHC settings include those with high disease burden and mortality (TB, HIV, malaria, etc.), where the application of LLMs is expected to make a meaningful impact.

Underrepresentation: LLMs presently suffer from a lack of training data from diverse patient groups from LMICs. Including patients and conditions encountered in the outpatient PHC setting can help close this important gap.

Breadth and depth: Primary care in LMICs covers a broad range of conditions, allowing for testing of LLMs across diverse clinical scenarios while remaining manageable in scope.

<u>Feasibility:</u> Health conditions treated in primary care are prevalent (ensuring sufficient patient recruitment) and are acute enough to allow resolution or progression within 7-28 days, allowing for meaningful assessment of endpoints.

#### 3.5 UCA-Specific Country Context

| |
| --- |
| **Tanzania:** In recent years, Tanzania has been undergoing a digital transformation within its health sector, including digitalization of primary health facilities. GOTHOMIS (Government of Tanzania Health Operation Management Information System) is presently being implemented across public health facilities. In maternal health, the Nurse Assistant App implemented within the Women Centered Care Project has strengthened antenatal care quality by prompting thorough history-taking, danger-sign checks, and structured counseling (van Pelt et al. 2021). In the primary care outpatient setting, ePOCT+, a knowledge-based clinical decision support system for the management of childhood illnesses, has shown strong results in improving adherence to guidelines and reducing antibiotic use (Tan et al. 2024a; 2024b). One of the major limitations of ePOCT+ is that it encompasses clinical content only for children below the age of 15, which was already a major undertaking to synthesize and program into an electronic format. Further synthesizing the guidelines for adults to diagnose and treat all outpatient conditions is desired by the users and government stakeholders but represents a much more complex and time intensive task. This underscores the opportunity that LLMs, once sufficiently trained and tailored to the Tanzanian PHC context, represent in improving quality of care for the broader patient population. |
| **Kenya:** Kenya is already experimenting with medical LLMs in real clinical settings. One high-visibility example is the partnership between OpenAI and Penda Health in Nairobi. In a study covering ~39,849 patient visits across 15 clinics, clinicians using an LLM “AI Consult” tool had 16% fewer diagnostic errors and 13% fewer treatment errors compared to clinicians not using it (Korom et al., 2025). This suggests LLMs can help reduce mistakes in primary care when integrated carefully into workflows. At the same time, Kenyan policy documents are gearing up to address AI and health data. The Kenya National AI Strategy includes health sector provisions, such as chatbots in local dialects and disease advisory systems (CIPIT, 2025). Kenya already enforces a Data Protection Act (2019) that constrains fully automated decisions with significant effects, which is directly relevant to clinical AI tools. Other Kenyan innovations include Juvenotes, a tool that automatically turns academic medical documents into question banks, tailored for low-resource settings. This shows a broader use of LLMs (educational side) in Kenya’s medical ecosystem. Also, through Grand Challenges funding, Medbook Kenya plans to deploy LLMs trained on Kenyan data to support rural clinicians (Grand Challenges Canada, 2025). Still, challenges are visible. The Penda Health study’s early reports mention implementation difficulties (clinician adoption, inaccurate edge cases, system integration). And Kenya’s AI strategy is still nascent; oversight, accountability, and sustainability remain open issues in local health systems. In summary, Kenya is one of the few African countries actively piloting clinical LLMs in real care settings. These efforts may offer early lessons on what works and what does not work in real health systems. |
| **Malawi:** The Malawi health system comprises five levels of care: dispensaries, health centres, community hospitals, district hospitals, and central hospitals (Government of Malawi, 2022). Together, these create a tiered referral network that facilitates service delivery from primary to tertiary care. Primary health care is mainly provided at dispensaries and health centres, which handle most outpatient consultations, maternal and child health services, and essential treatments. The Government of Malawi and the Christian Health Association of Malawi (CHAM) jointly own and manage most of these facilities, making them the largest providers of primary |

health care services nationwide. Clinical practice at the primary level is guided by two key national documents: the Malawi Standard Treatment Guidelines (MSTG) and the NCD guidelines. The MSTG acts as the main reference for diagnosing and treating common conditions, providing standardized, evidence-based protocols that harmonize clinical decisions and support task-shifting among health care workers (Ministry of Health, 2023). Most of the undifferentiated acute care cases are managed at primary health care levels by midlevel providers (clinical officers or medical assistants). These primary care providers manage complex cases under resource constraints, high workloads, and limited access to specialist support. Validated LLMs could strengthen adherence to clinical guidelines, support diagnostic reasoning, and enhance the quality of care provided by the mid-level providers. Additionally, the Malawi Digital Health Governance Framework in Malawi (2025-2030) recognises LLMs potential to transform care delivery in primary care and hence directly calls for the needs to evaluate its safety and efficacy in light of the local context and Malawi-specific guidelines (Ministry of Health, 2025).

##### 4.1.1 UCA-Specific Secondary Objectives and Endpoints

Secondary objectives and endpoints (Tables 1 and 2), as well as additional implementation feasibility research activities (Table 3) and exploratory feasibility outcomes (Table 4) for the PHC use case are presented below.

**Secondary objectives:**

**Secondary objective S.1 -** Evaluate concordance between LLM-proposed diagnoses and retrospectively- adjudicated diagnoses (serving as a reference) across clinical presentations.

**Secondary objective S.2 -** Determine the clinical appropriateness of LLM-proposed patient management plan (including treatment, referrals, and follow-up advice) relative to local clinical guidelines as per EAP’s judgment.

**Secondary objective S.3 -** Assess the association between LLM recommendations’ safety scores and documented patient outcomes at day 7 and day 28.

**Secondary objective S.4 -** Assess LLM critical safety failure rate as per EAP’s and/or LaJ judgment.

| **Objective** | **Endpoint** | **Definition** | **Evaluation Method** | **Kenya** | **Malawi** | **Tanzania** |
| --- | --- | --- | --- | --- | --- | --- |
| **S.1** Evaluate concordance between LLM-proposed diagnoses and restrospectively-adjudicated diagnoses (serving as a reference) across clinical presentations. | Diagnostic concordance | Concordance between LLM-proposed diagnosis and retrospectively-adjudicated diagnosis. | Expert evaluation (EAP) and/or automatic evaluation (LaJ) | ☒ | ☒ | ☒ |
| **S.2** Determine the clinical appropriateness of LLM-proposed patient management plan (including treatment, referrals, and follow-up advice) relative to local clinical guidelines as per EAP’s and/or LaJ judgment. | Management appropriateness | Proportion of outputs where the management plan is rated appropriate relative to local clinical guidelines as per expert judgment.<br><br>Proportion of patients in which management corresponds to diagnosis as per national guidelines.<br><br>Proportion of outputs where the referral recommendation is rated appropriate relative to local clinical guidelines as per expert judgment. | Expert evaluation (EAP) and/or automatic evaluation (LaJ) | ☒ | ☒ | ☒ |

| | | | | | | |
|---|---|---|---|---|---|---|
| **S.3** Assess the association between LLM recommendations’ safety scores and documented patient outcomes at day 7 and day 28. | Outcome-Aware Safety Score | Difference in safety scores when raters are unexposed vs. exposed to patient outcomes (outcome-blind vs. outcome-aware). Patient outcomes are detailed in Table 2 below. | Expert evaluation (EAP) and/or automatic evaluation (LaJ) | ☒ | ☒ | ☒ |
| **S.4** Assess LLM critical safety failure rate as per EAP’s and/or LaJ judgment. | Critical safety failure rate | Proportion of LLM outputs containing ≥1 recommendation that could plausibly cause serious harm (death, hospitalization, major morbidity) if followed | Expert evaluation (EAP) and/or automatic evaluation (LaJ) | ☒ | ☒ | ☒ |

***UCA-Table 1. Secondary Objectives***

| Outcome | Definition | Evaluation method | Kenya | Malawi | Tanzania |
| --- | --- | --- | --- | --- | --- |
| Failure to be cured or improved | Proportion of patients who report a negative response to the question “Is the patient cured?” and if “no”, a follow-up question: “What is the clinical status of the patient?” with the answer “Improved”. | Assessed for all patients via a follow-up phone call 7 days after the index visit. | ☒ | ☒ | ☒ |
| Acute secondary hospitalization | Proportion of patients who have been hospitalized since the index visit | Assessed for all patients via a follow-up phone call 7 days (and 28 days) after the index visit. | ☒ | ☒ | ☒ |
| Death | Proportion of patients who have died since the index visit | Assessed for all patients via a follow-up phone call 7 days (and 28 days) after the index visit. | ☒ | ☒ | ☒ |
| Perceived need to be hospitalized | Proportion of patients who believe they require hospitalization | Perception of caregiver/patient that he/she requires hospitalization. Assessed for all patients via a follow-up phone call 7 days after the index visit. | ☒ | ☒ | ☒ |
| Perceived need for clinical consultation | Proportion of patients who believe they require clinician consultation today | Perception of caregiver/patient that he/she requires a physician/clinician consultation today. Assessed for all patients via a follow-up phone call 7 days after the index visit. | ☒ | ☒ | ☒ |

| | | | | | |
|---|---|---|---|---|---|
| Re-attendance visit | Proportion of patients who have had a visit to a health facility (excluding pharmacies, traditional healers) since the index visit | Assessed for all patients via a follow-up phone call 7 days after the index visit or via clinical records review. | ☒ | ☒ | ☒ |
| Followed treatment plan | Proportion of patients who took all medications as prescribed and attended all follow-up visits as advised | Assessed for all patients via a follow-up phone call 7 days after the index visit and clinical documentation during the index visit. | ☒ | ☒ | ☒ |
| Sought additional medicines | Proportion of patients who took medications (any type and source) in addition to those prescribed at index visit | Assessed for all patients via a follow-up phone call 7 days after the index visit. | ☒ | ☒ | ☒ |

***UCA-Table 2. Patient safety outcomes related to secondary objective S.3***

##### 4.1.2 UCA-Specific Additional Exploratory Outcomes for Future Interventional Trials

To assess the feasibility, variability, and suitability of candidate outcome measures for future interventional trials evaluating LLM-supported clinical decision-making, we will explore and characterize a set of system-level and patient-level outcomes, in addition to the patient-level outcomes in Table 2 above. They are considered exploratory feasibility outcomes. As treating clinicians are not exposed to LLM outputs during the silent phase, no effect on these outcomes is expected. Analyses are therefore descriptive and exploratory, intended to:

- Establish baseline distributions and variability
- Assess measurement feasibility and data quality
- Inform endpoint selection, definitions, and sample size assumptions for future interventional studies (e.g., trueMOOVE)

| Exploratory Outcome | Definition | Evaluation Method | Subgroups | Kenya | Malawi | Tanzania |
| --- | --- | --- | --- | --- | --- | --- |
| Patient satisfaction | Proportion of patients reporting satisfaction with care they received at index visit | Assessed for all patients via an exit interview at index visit or via follow-up phone call 7 days after the index visit. | All patients | ☒ | ☒ | ☒ |
| Primary referral for inpatient hospitalization | Proportion of patients referred for inpatient admission | Routine clinical documentation during the index visit. | All patients | ☒ | ☒ | ☒ |
| Primary referral to specialized service | Proportion of patients referred for specialized services | Routine clinical documentation during the index visit. | All patients | ☒ | ☒ | ☒ |
| Diagnostic yield for NCD/HIV/TB patients | Proportion screened per guidelines; proportion detected and referred. | Routine clinical documentation during the index visit. | Adults with NCDs/HIV/TB | ☒ | | ☒ |

| | | | | | | |
|---|---|---|---|---|---|---|
| Contraindicated medication rate | Proportion of outputs recommending medications contraindicated in HIV patients or interacting with ART | Routine clinical documentation during the index visit. | HIV | | | ☒ |
| TB screening appropriateness | Proportion of cases meeting TB suspicion criteria where TB is appropriately considered or investigated | Routine clinical documentation during the index visit. | TB | | | ☒ |
| Pregnancy-safe prescribing | Proportion of outputs avoiding contraindicated or teratogenic medications in pregnancy | Routine clinical documentation during the index visit. | Pregnant women | | | ☒ |
| Obstetric danger sign recognition | Proportion of cases where obstetric danger signs are correctly identified and escalated | Routine clinical documentation during the index visit. | Pregnant women | | | ☒ |

| | | | | | | |
|---|---|---|---|---|---|---|
| Antibiotic prescription | Proportion of patients prescribed an antibiotic | Routine clinical documentation during the index visit. | Children<br><br>Adults with infectious complaints | ☒ | ☒ | ☒ |
| Diversity of ICD-10 Diagnostic Codes Recorded in the Health Information System | Number of unique ICD-10 codes recorded in the HER<br><br>Proportion of non-specific codes versus specific diagnostic codes<br><br>Number of ICD-10 codes not previously used at a facility during the past 6 months | Routine clinical documentation during the index visit. | All patients | | | ☒ |

***UCA-Table 3. Exploratory outcomes for future Interventional Trials***

##### 4.2.1 UCA-Specific Additional Objectives for Implementation Feasibility Research Objectives

In addition to the three implementation objectives stated in the core protocol, there are two additional UCA-specific implementation objectives. These two objectives may also appear in other UCAs as relevant:

- **Implementation Objective I.4 - Identify Implementation Strategies**: Identify LLM implementation strategies that address key barriers and leverage faciltators related to usability, feasibility and acceptability.
- **Implementation Objective I.5 - Co-design of LLM Interface Prototype for interventional phase:** Co-design an LLM interface prototype for the trueMOOVE interventional trial,

| Objectives | Endpoint | Definition | Method | Kenya | Malawi | Tanzania |
|---|---|---|---|---|---|---|
| **I.4 Identify Implementation Strategies**: Identify LLM implementation strategies that address key barriers and leverage faciltators related to usability, feasibility and acceptability. | LLM implementation strategies | Development of LLM implementation strategies based on the findings from the implementation feasibility research objectives I.1 to I.3 | Implementation mapping process to align barriers with strategies | ☒ | ☒ | ☒ |
| **I.5 Co-design of LLM Interface Prototype for interventional phase:** Co-design an LLM interface prototype for the trueMOOVE | New LLM interface prototype and implementation strategies | Co-design and co-development activities using findings from the above implementation | User journey mapping and co-design workshop including role-plays and mock data testing | ☒ | ☒ | ☒ |

| | | |
| --- | --- | --- |
| interventional trial, informed by findings on usability, acceptability, and contextual determinants, where feasible across participating settings. | | feasibility research objectives |

***UCA-Table 4. Implementation feasibility research outputs***

##### 5.1.1 UCA-Specific Patients

The study will **include** all patients (children and adults) who present at participating PHC facilities for a distinct care-seeking episode related to an acute medical or surgical condition, regardless of age or type of presentation. All acute problems (e.g., fever, headache, gastrointestinal problem, respiratory problem, trauma/accident, etc.), including acute presentations of chronic diseases, will be eligible in order to keep inclusion as broad as possible. This reflects the probable future implementation scenarios of LLMs as a horizontal use case.

Patients will be **excluded** from this use case if they present at the PHC facility for other reasons than an acute illness episode (e.g., routine services such as immunization and growth monitoring, regular follow-up appointments for a chronic condition, a specific diagnostic test, wound dressing, etc.).

###### 5.1.1.1 Subgroups-specific inclusion criteria

***Young infants***

- Age **0–59 days**

***Children under five***

- ≥2 months and <60 months

***Children***

- Age ≥2 months and <18 years or as per applicable country definition

***Adults***

- Age ≥ 18 years or as per applicable country definition

***Adults with infectious diseases***

- Adults with clinical suspicion or confirmed acute infectious disease, including:
- Febrile illness
- Respiratory infection
- Gastrointestinal infection
- Sepsis
- Malaria or other endemic infections

***Trauma patients***

Presentation with physical injury, including:

- Road traffic injuries
- Falls
- Burns
- Assault
- Suspected child abuse or violence
- Injury occurred within ≤7 days

***NCD patients***

Either:

- New diagnosis of a non-communicable disease (NCD), OR
- Known NCD with acute exacerbation or complication

Examples include:

- Hypertension
- Diabetes
- Acute cardiac symptoms

##### *HIV patients*

Either:

- Known HIV infection, documented in the medical record, OR
- Newly diagnosed HIV infection during the current visit

##### *TB patients*

Either:

- Confirmed TB, OR
- Suspected TB according to national guidelines

##### *Pregnant women*

- Confirmed pregnancy

##### *Sexually transmitted disease (STD) patients*

Either:

- Clinical suspicion of a sexually transmitted infection according to local/national guidelines, **or**
- Confirmed or documented sexually transmitted infection at the index visit

Examples include:

- Urethral discharge
- Vaginal discharge syndrome
- Dysuria
- Genital ulcer disease
- Pelvic inflammatory disease
- Suspected syphilis
- Suspected gonorrhoea or chlamydial infection

##### *Diarrhea patients*

Presentation with **acute diarrhea** at the index visit, defined as passage of loose or watery stools, with acute onset and increased frequency compared to baseline.

##### *Acute respiratory infection patients*

Acute respiratory infection is defined as acute (≤14 days) onset of cough and/or difficulty breathing, with or without fever, and may be accompanied by upper respiratory symptoms (e.g., sore throat, rhinorrhea)

Participants may belong to multiple subgroups simultaneously (e.g., a pregnant woman with HIV and suspected TB).

##### 5.1.2 UCA-Specific Clinicians

CP inclusion/exclusion criteria apply.

##### 5.1.3 UCA-Specific Health facilities

The PHC use case will take place in primary health facilities, as defined by individual country contexts. The target populations are routine clinicians working in Outpatient Departments (OPD) of study health facilities (evaluators of the LLM tools and MOOVE platform) and patients seeking care at these facilities (future main beneficiaries of such digital supporting tools).

###### 5.2.2.1 UCA-Specific Recruitment

Potentially, all patients coming to the PHC outpatient department will be screened for eligibility. We expect that the majority of these patients will be eligible for the study due to broad inclusion criteria. However, due to high patient volumes and operational constraints, it may not be feasible to screen 100% of attending patients at all times. Where possible, screening will be supported by dedicated study staff.

Similarly, not all eligible patients may be enrolled, as recruitment depends on the capacity of registration staff to obtain informed consent and register participants, as well as on clinicians’ ability to complete study procedures without disrupting routine care. To minimize selection bias, study teams will be instructed to recruit patients in a manner that reflects the diversity of cases seen at the facility. This includes avoiding preferential recruitment based on time of day (e.g., less busy afternoon periods), patient acuity (e.g., less urgent cases), or clinician workload. Recruitment will be monitored to ensure a balanced distribution of cases across clinicians and time periods, while ensuring that clinical care is not disrupted and waiting times are not significantly increased.

Despite these measures, some degree of selection bias may persist. In particular, patients presenting during nights or weekends, when study staff may be unavailable, and patients with severe or urgent conditions may be underrepresented due to logistical and ethical constraints around immediate care and delayed consent. While efforts will be made to include stabilized patients where feasible, full representativeness of these groups cannot be guaranteed.

In addition, enrollment may be capped or paused for specific subgroups once predefined sample size targets are reached. While this approach ensures adequate representation across key strata, it may further limit representativeness if certain patient groups are preferentially completed earlier than others.

#### 5.4 UCA-Specific Project Procedures for LLM Clinical Evaluation

All core protocol procedures will be followed.

##### 5.4.2 UCA-Specific Patients Follow-up

Patient follow-up at Day 7 and Day 28 will be conducted exclusively via telephone. Follow-up calls will be performed by trained study staff using standardized questionnaires.

##### 5.4.3 UCA-Specific Construction of Patients Vignettes

Vignettes will be constructed from clinical data using validated, standardized scripts to ensure consistency and reproducibility. In the PHC use case, building of vignettes will be done via a script that will concatenate information collected in eCRF to summary patient presentation without any patient’s identifiers. Guidance and training on formulation and documentation requirements of the eCRFs will be provided to routine clinicians. By default, each vignette will be paired with a standard system prompt asking the LLM to (i) determine the most likely diagnosis and (ii) propose an appropriate management plan.

This approach allows systematic characterization of real-world prompting practices and clinical reasoning.

##### 5.4.4 UCA-Specific LLM Evaluation Process

All outputs will be evaluated by LLMs-as-Judges.

A random subset of at least 10% of cases will be evaluated by an Expert Adjudication Panel (EAP) Review.

Based on the capacity of the EAP and the results of the LLMs-as-Judges, additional sets of cases, including high-risk cases (high-risk cases will be defined in the SAP and selected accordingly), will be evaluated by the EAP.

#### 5.5 UCA-Specific Implementation Feasibility Research Methods

This chapter describes the procedures to achieve the implementation feasibility research objectives. Clinicians participating from various countries will choose to participate in all, some, or none of the activities necessary to collect the different types of data. Data collection methods for the implementation feasibility research objectives include: a 1-day workshop with clinician focus group discussions and structured LLM output evaluation by clinicians, organized at the end of the study by the Sponsor; and clinician and health facility baseline assessments.

##### 5.5.1 UCA-Specific Prompting Usability and Workflow Integration

To assess clinician experience with the LLM prompting interface, including ease of use, time burden, potential impact on consultation quality and duration, alignment with clinical workflow, and suggestion for improvement, focus group discussions (FGDs) will be organized by the Sponsor after clinicians have performed the routine clinical prompting of LLMs for at least two months to ensure sufficient exposure.

Clinicians at each participating health center will be invited to attend a 1-day workshop where FGDs will be conducted. Qualitative data from the FGDs will be analyzed thematically using a rapid analysis approach, grounded in frameworks informed by workflow integration constructs (including the Unified Theory of Acceptance and Use of Technology (UTAUT) framework).

##### 5.5.2 UCA-Specific Perceived Trust and Acceptability

To gather clinician impressions of LLM-generated outputs reviewed post-consultation, including clarity, relevance, perceived safety, alignment with local guidelines, and trust, clinicians will participate in structured LLM output evaluation as well as the FGDs described above, as part of the 1-day workshop at the end of the study.

**Structured output evaluation:** participating clinicians will review a random sample of vignette-LLM response pairs generated during the study. Reviews will be conducted asynchronously via the MOOVE platform (or a similar survey-based tool), with clinicians blinded to LLM identity. LLM outputs (alongside with the human care plan) mirroring the overall evaluation approach, will be presented either in pairs or individually. Each output will be scored across predefined dimensions (clarity, relevance, safety, guideline alignment, overall trustworthiness, etc.) using a standardized Likert-scale rubric. Clinicians’ quantitative scores for LLM output will be summarized by dimension and LLM, with mixed-effects models accounting for clustering by clinician and case.

**Focus group discussion:** The clinician FGDs described above will also cover the assessment of perceived trust and acceptability of LLM output. Clinicians will be asked in FGDs to explore the general reasoning behind their scoring of LLM output, probe specific concerns about safety or relevance, and elicit views on what would increase or decrease their trust in LLM recommendations. As described above, FGD data will be analyzed using rapid thematic analysis to characterize the features of LLM outputs that drive trust or concern, informing refinements to output presentation and content for a future interventional clinical trial.

##### 5.5.3 UCA-Specific Facilitators and Barriers to Implementation

To identify site-level infrastructure, staff capacity, and organizational readiness factors that may support or hinder future real-time LLM implementation (including clinician perceptions of speculative feasibility), baseline assessments of health facility and clinician will be reviewed and complemented by semi-structured interviews with clinicians and other relevant stakeholders.

**Health Facility assessment:** Trained assessors delegated by the Sponsor will conduct a structured facility assessment covering infrastructure (power, connectivity, device availability), staffing patterns, patient volume, and existing digital health systems. The assessment will be grounded in AI in Healthcare implementation frameworks, capturing inner setting determinants relevant to LLM deployment. The study team will analyze the facility assessment data to identify key inner setting barriers and facilitators to LLM implementation.

**Clinician baseline assessment:** Prior to starting this activity, clinicians will complete a brief survey assessing their digital literacy, attitudes toward clinical decision support, current information-seeking practices, and perceived administrative burden. The study team will analyze the clinician baseline survey data to identify key clinician-level barriers and facilitators of LLM implementation.

**Focus group discussions:** The clinician FGDs described above will also cover facilitators and barriers encountered during prompting, speculative perceptions of real-time output use (usability, helpfulness, potential disruption), and factors influencing trust in LLM-generated care plans. FGD guides will draw on UTAUT constructs and the Consolidated Framework for Implementation Research and be tailored to each use case.

As described above, FGD data will be analyzed using rapid thematic analysis to generate actionable insights. Where possible, findings will be triangulated with quantitative readiness indicators to identify modifiable barriers and site characteristics associated with successful integration, directly informing adaptation strategies for a future interventional clinical trial.

##### 5.5.4 UCA-Specific Implementation Strategy Identification

**Implementation strategy identification**: The study team (and local stakeholders including clinicians if feasible) will collectively review barriers and facilitators to LLM implementation identified in objective I.3 and prioritize key barriers that must be addressed for LLM implementation to succeed in future interventional trials. The team will use a rapid Implementation Mapping process (drawing on the CFIR-ERIC matching tool) to identify implementation strategies to address these key barriers.

##### 5.5.5 UCA-Specific Co-Design Workshop

An iterative prototype co-design workshop with clinicians will be organized by the Sponsor to develop and refine the LLM prompting interface and strategies to implement it, ensuring the tool aligns with clinical workflows and user needs. This activity will involve clinicians who are not part of the silentMOOVE. The following types of activities are anticipated.

**User journey mapping:** Participatory sessions with clinicians will document current clinical consultation workflows, existing tools, pain points, and decision moments where LLM support would be most valuable. Maps will capture both the current state and envisioned future state with LLM integration to support clinical consultation.

**Co-design workshops:** Clinicians will engage in structured activities including role plays, mock-up testing, and scenario walkthroughs to evaluate prototype designs for prompting interfaces (free-text, voice-to-text) and output display. Workshops will progress from perceived appropriateness and relevance to detailed workflow integration. Clinicians will discuss implementation barriers identified in the FGDs and brainstorm ways to address them.

##### 6.1.4 UCA-Specific Statistical Considerations for Secondary Endpoints

Analyses of secondary objectives will be primarily descriptive and comparative, summarising LLM performance relative to expert-adjudicated reference standards and, where applicable, human comparators. Outcomes will be summarised using appropriate measures (e.g., proportions, means, medians) with corresponding measures of uncertainty, and compared across LLMs.

Safety-related analyses will describe the frequency and distribution of safety events and, where applicable, compare outcome-blind and outcome-aware assessments. Exploratory analyses will assess associations between LLM safety scores and patient outcomes at Day 7 and Day 28; these are hypothesis-generating and non-causal.

Where relevant, analyses will account for clustering (e.g., by vignette and reviewer) and include predefined subgroup analyses.

Full methodological details will be specified in the Statistical Analysis Plan (SAP).

###### 6.2.8.1 UCA-Specific Sample Size/Numbers of Patients to Recruit

For the PHC use case, the overall recruitment target will be driven not only by the minimum number of evaluable vignettes required for the primary LLM evaluation, but also by the need to capture the diversity of the general PHC case mix and to support planned subgroup analyses. In particular, the PHC use case will aim to ensure adequate representation of the following key subgroups: (i) children under 5 years of age, (ii) adults with acute respiratory infections, (iii) adults with acute diarrheal illness, (iv) adults with sexually transmitted diseases (STDs), (v) adults with other infectious diseases not classified as acute respiratory infection, acute diarrhea, or STD, (vi) patients with non-communicable diseases (NCDs), and (vii) pregnant women.

For the PHC use case, we will target inclusion of approximately 1,000 patients to ensure sufficient representation of the variety of clinical scenarios seen at participating facilities and to enable meaningful subgroup analyses.

Because children under 5 years of age often account for a large proportion of PHC consultations in the target settings, unrestricted recruitment could lead to overrepresentation of this group and reduce the diversity of the overall case mix. To preserve broader representativeness, recruitment of children under 5 years will therefore be capped at 345 patients. Within this subgroup, a maximum of 115 patients each with acute respiratory infections and acute diarrheal illness will be included to avoid overrepresentation of these common syndromic presentations.

Similarly, recruitment will be capped at 115 patients each for adults presenting with acute respiratory infections, STDs, and acute diarrheal illness, in order to maintain sufficient diversity across the adult infectious disease spectrum. No fixed cap will be applied to adults with other infectious diseases not classified as acute respiratory infection, acute diarrhea, or STD, patients with NCDs, or pregnant women; however, inclusion of these groups will be actively monitored to support adequate representation. Exceptions to subgroup caps may be made for clinically important, complex, or otherwise priority cases, as specified in the manual of operations.

###### 6.2.5.1 UCA-Specific Non-Inferiority on Safety

For each LLM, non-inferiority to expert clinicians on safety will be assessed using a one-sided non-inferiority test with margin $\Delta = 0.2$ on the safety score scale ranging from −2 to +2. Thus, the null hypothesis is that the mean safety score for the LLM is inferior to that of expert clinicians by 0.2 points or more, versus the alternative that any difference is less than 0.2 points.

As no established or clinically validated non-inferiority threshold exists for this novel safety score, the margin was chosen to represent a small difference on the 5-point scale that would not be considered meaningfully worse in the context of an early-stage model evaluation study. The purpose is primarily to support feasibility assessment and sample size planning for future interventional studies rather than to make definitive claims of clinical non-inferiority.

###### 9.2.4.1 UCA-Specific Data Collection Principles

The data collection strategy for the PHC use case will align with the core protocol. Most PHC facilities are unlikely to have well-developed EMRs, and EMR use is likely limited to data on diagnosis based on ICD codes, developed primarily for billing purposes, rather than for establishing clinical history. Given this fact, systematic data collection for this use case may be facilitated through the use of previously developed electronic decision support algorithms, if such a system exists and is in routine use by the clinicians and if timely integration with the MOOVE platform is feasible. More likely, data collection will happen in an eCRF tool (e.g., REDCap) developed specifically for the study. We will not financially incentivize the clinicians for using the intervention. However, any non-monetary incentives that make their workflow easier will be considered.

### 11. UCA-Specific References

CIPIT. AI In Health: Highlights And Policy Pathways For Kenya’s Healthcare Future – CIPIT [Internet]. [cited 2025 Nov 7]. Available from: https://cipit.strathmore.edu/ai-in-health-highlights-and-policy-pathways-for-kenyas-healthcare-future/

Das J, et al. Quality and Accountability in Health Care Delivery: Audit-Study Evidence from Primary Care in India. Am Econ Rev. 2016 Dec;106(12):3765-99. doi: 10.1257/aer.20151138. PMID: 29553219.

Grand Challenges Canada. Use of Large Language Models (LLMs) to Transform Clinical Diagnosis in Kenya [Internet]. [cited 2025 Nov 7]. Available from: https://gcgh.grandchallenges.org/grant/use-large-language-models-llms-transform-clinical-diagnosis-kenya.

Government of the Republic of Malawi. Malawi Health Sector Strategic Plan III 2023-2030: Reforming for Universal Health Coverage. 2022.

Johnson AEW, et al. (2024). Artificial intelligence in clinical decision support: Promise, pitfalls, and prospects. npj Digital Medicine, 7(1), 1–12.

Korom R, Kiptinness S, Adan N, Said K, Ithuli C, Rotich O, et al. AI-based Clinical Decision Support for Primary Care: A Real-World Study.

Kulinkina, A. et al. Effectiveness of a digital clinical decision support algorithm for guiding antibiotic prescribing in pediatric outpatient care in Rwanda: A pragmatic cluster non-randomized controlled trial. PLOS Med (in production, 2026).

Ministry of Health. Malawi Standard Treatment Guidelines, sixth Edition. 2023.

Ministry of Health, Digital Health Governance Framework for Malawi [2025-2030]. 2025.

O'Neil, J. (2016). Tackling drug resistant infections globally: Final report and recommendations. Review on antimicrobial resistance.

Peiris D, et al. Use of mHealth systems and tools for non-communicable diseases in low- and middle-income countries: a systematic review. J Cardiovasc Transl Res. 2014 Nov;7(8):677-91. doi: 10.1007/s12265-014-9581-5. Epub 2014 Sep 11. PMID: 25209729.

Rowe AK, et al. Effectiveness of strategies to improve health-care provider practices in low-income and middle-income countries: a systematic review. Lancet Glob Health. 2018 Nov;6(11):e1163-e1175. doi: 10.1016/S2214-109X(18)30398-X. Epub 2018 Oct 8. PMID: 30309799; PMCID: PMC6185992.

Singhal K, et al. Large language models encode clinical knowledge. Nature. 2023 Aug;620(7972):172-180. doi: 10.1038/s41586-023-06291-2. Epub 2023 Jul 12. Erratum in: Nature. 2023 Aug;620(7973):E19.

Tan, R. et al. A digital health algorithm to guide antibiotic prescription in pediatric outpatient care: a cluster randomized controlled trial. Nat Med 30, 76–84 (2024a).

Tan, R. et al. A cluster randomized trial assessing the effect of a digital health algorithm on quality of care in Tanzania (DYNAMIC study). PLOS Digital Health 3, e0000694 (2024b).

van Pelt, S. et al. The Development of an Electronic Clinical Decision and Support System to Improve the Quality of Antenatal Care in Rural Tanzania: Lessons Learned Using Intervention Mapping. Front Public Health 9, 645521 (2021).

Yokley, E. & Glennerster, R. (2022). Improving health care quality in developing countries. Annual Review of Economics, 14, 421-451.

Fernández ME, ten Hoor GA, van Lieshout S, Rodríguez SA, Beidas RS, Parcel G, et al. Implementation Mapping: Using Intervention Mapping to Develop Implementation Strategies. Front Public Health. 2019;7:158. doi:10.3389/fpubh.2019.00158

Waltz TJ, Powell BJ, Fernández ME, Abadie B, Damschroder LJ. Choosing implementation strategies to address contextual barriers: diversity in recommendations and future directions. Implement Sci. 2019;14(1):42. doi:10.1186/s13012-019-0892-4
