## Supplemental File 4 for "Evaluating large language models for clinical decision support in resource-constrained settings: protocol for a multicountry prospective observational platform study with a primary healthcare use case (silentMOOVE)"

| | |
|---|---|
| **Protocol title:** | MOOVE: Massive Open Online Validation and Evaluation of Large Language Models for Resource-Constrained Settings — A study of contextual awareness, safety, and accuracy |
| **Protocol number:** | silentMOOVE_Core_Protocol, Version 1.0, 30.04.2026<br>Use Case Appendix: Primary Healthcare (PHC), Version 1.0, 30 April 2026 |
| **Investigator name (First and last name)** | Prof. Mary-Anne Hartley |
| **Document date:** | Nov 13 2026 (version 1.0) |

### Expert Adjudication Panel (EAP) Charter

#### silentMOOVE-PHC Use Case

**Study title:** *Evaluating Large Language Models as Clinical Decision Support Tools in Primary Healthcare Settings: A Multi-Country Comparative Validation Study Using Expert-Adjudicated Clinical Vignettes*
**Project:** Massive Open Online Validation and Evaluation (MOOVE) Initiative
**Study phase:** silentMOOVE-PHC
**Countries:** Kenya, Malawi, and Tanzania

---

#### 1. Project Description

The silentMOOVE-PHC study is the second phase of the MOOVE evaluation framework. It assesses the performance and safety of multiple large language models (LLMs) in responding to real-world clinical cases relevant to primary healthcare settings in Kenya, Malawi, and Tanzania.

Approximately 200–300 clinical vignettes per country will be developed and extracted from clinical data collected by participating partners in accordance with the approved study protocol. The vignettes will reflect real-world primary healthcare presentations across clinical areas such as internal medicine, pediatrics, obstetrics and gynecology, surgery, and other relevant specialties.

LLM-generated responses will be compared with benchmark responses from treating clinicians and reviewed by members of the Expert Adjudication Panel (EAP) during structured evaluation workshops known as valiDATAthons. The study findings will help determine models performance.

---

#### 2. Role of the EAP

The Expert Adjudication Panel provides independent clinical expertise for the evaluation of LLM-generated responses.

EAP members are expected to apply their clinical knowledge objectively and consistently, taking into account:

- The clinical information provided in the vignette
- Relevant national or local clinical guidelines
- The primary healthcare setting and available resources
- The need for appropriate treatment, stabilization, referral, and follow-up

The role of EAP members is to provide independent assessments in accordance with the evaluation procedure described in the approved study protocol (see section 3.A below for more details).

---

#### 3. Responsibilities of EAP Members

EAP members agree to fulfill the following responsibilities:

##### A. Participate in study activities

- Participate in one-day scheduled valiDATAthons, and complete the related study activities:
  - Attend the study orientation and training sessions.
  - Become familiar with the MOOVE platform, evaluation criteria, and study procedures.
  - Complete the registration (demographic) form and the pre- and post-study surveys.
  - Evaluate care plans for clinical cases. For each assigned comparison:
    - Read the vignette and responses carefully.
    - Follow the instructions provided during orientation and training, applying your clinical knowledge.
    - Select the preferred response or indicate that the responses are equivalent.
    - Score each response using the predefined evaluation dimensions on the MOOVE platform.
    - Base your assessment on clinical content, safety, and practical usefulness rather than writing style alone. Consider whether each response is appropriate for the stated setting and available resources.
    - Complete all required ratings independently, accurately, and to the best of your clinical judgment. Do not use generative AI or other unauthorized external tools during the evaluation.
  - Seek clarification whenever the instructions, vignettes, responses, or scoring criteria are unclear.

##### B. Maintain independence and confidentiality

EAP members will:

- Disclose any actual, potential, or perceived conflict of interest (see below).
- Avoid favoring or disadvantageing any model, institution, country, or study team member.
- Keep all vignettes, responses, scores, study materials, and preliminary findings confidential.
- Refrain from copying, photographing, distributing, publishing, or discussing study materials outside the authorized study team.
- Access the study platform only through their own assigned account and credentials.
- Refrain from sharing their account or credentials with anyone else.
- Complete their evaluations without consulting other EAP members, unless specifically instructed to participate in a group adjudication process.

##### C. Report concerns

EAP members should promptly notify the study team of:

- Errors, inconsistencies, or ambiguities in a vignette or response
- Technical problems that may affect an evaluation
- The accidental inclusion or disclosure of identifiable patient or personal information
- Any breach of confidentiality
- Any conflict of interest or concern regarding study conduct

---

#### 4. Acknowledgment and Agreement

By signing below, I confirm that:

- I have read and understood this EAP Charter.
- I understand and accept my responsibilities as an EAP member.
- I agree to participate independently, objectively, and in accordance with the approved study protocol and procedures explained.
- I will maintain the confidentiality of all study information and materials.
- I will disclose any actual, potential, or perceived conflict of interest at the bottom of this form.
- I will not use generative AI or other unauthorized external tools during the evaluation process.
- I will promptly report any concerns, technical issues, or accidental disclosure of identifiable or confidential information.
- I understand that failure to comply with these requirements may result in my removal from the EAP.

#### EAP Member Information and Signature

**Name:** ______________________________

**Professional title/role:** ______________________________

**Institution:** ______________________________

**Country:** ______________________________

**Email:** ______________________________

### Conflict of Interest Declaration

☐ I have no conflicts of interest to declare.

☐ I have declared an actual, potential, or perceived conflict of interest below:

______________________________________________

______________________________________________

______________________________________________

**Signature:** ______________________________________________

**Date:** ______________________________________________
