## Supplemental File 6 for "Evaluating large language models for clinical decision support in resource-constrained settings: protocol for a multicountry prospective observational platform study with a primary healthcare use case (silentMOOVE)"

STROBE Statement—Checklist of items that should be included in reports of ***cohort studies***

|  | Item No | Recommendation | Page Number | |
| --- | --- | --- | --- | --- |
| **Title and abstract** | 1 | (*a*) Indicate the study’s design with a commonly used term in the title or the abstract | | Title page (study design); page 1 (abstract) |
|  |  | (*b*) Provide in the abstract an informative and balanced summary of what was done and what was found | Page 1 and N/A: study protocol contains no results | |
| Introduction | | |  | |
| Background/rationale | 2 | Explain the scientific background and rationale for the investigation being reported | Pages 2–3 | |
| Objectives | 3 | State specific objectives, including any prespecified hypotheses | Page 4 | |
| Methods | | |  | |
| Study design | 4 | Present key elements of study design early in the paper | Pages 1 and 3 (study design) | |
| Setting | 5 | Describe the setting, locations, and relevant dates, including periods of recruitment, exposure, follow-up, and data collection | Pages 3–5 and Table 2 (page 21) | |
| Participants | 6 | (*a*) Give the eligibility criteria, and the sources and methods of selection of participants. Describe methods of follow-up | Pages 4–5 (eligibility) and pages 5–6 (follow-up) | |
|  |  | (*b*) For matched studies, give matching criteria and number of exposed and unexposed | N/A: no matched study | |
| Variables | 7 | Clearly define all outcomes, exposures, predictors, potential confounders, and effect modifiers. Give diagnostic criteria, if applicable | Page 4 (endpoints), page 6 (patient outcomes), page 10 (covariates) and Table 1 (page 20; evaluation criteria) | |
| Data sources/ measurement | 8* | For each variable of interest, give sources of data and details of methods of assessment (measurement). Describe comparability of assessment methods if there is more than one group | Pages 5–6 (clinical data), page 7 (expert ratings) and page 8 (LaJ ratings) | |
| Bias | 9 | Describe any efforts to address potential sources of bias | Page 5 (recruitment), page 7 (masking and random sampling) and page 8 (LaJ prompting) | |
| Study size | 10 | Explain how the study size was arrived at | Page 5 (recruitment target) and pages 8–9 (sample size) | |
| Quantitative variables | 11 | Explain how quantitative variables were handled in the analyses. If applicable, describe which groupings were chosen and why | Page 9 (mean scores) and page 10 (binary measures) | |
| Statistical methods | 12 | (*a*) Describe all statistical methods, including those used to control for confounding | Pages 9–10 | |
|  |  | (*b*) Describe any methods used to examine subgroups and interactions | Page 4 (subgroups) and page 10 (subgroup analysis) | |
|  |  | (*c*) Explain how missing data were addressed | Page 10 | |
|  |  | (*d*) If applicable, explain how loss to follow-up was addressed | Page 10 | |
|  |  | (*e*) Describe any sensitivity analyses | Page 10 | |
| Results | | |  | |
| Participants | 13* | (a) Report numbers of individuals at each stage of study—eg numbers potentially eligible, examined for eligibility, confirmed eligible, included in the study, completing follow-up, and analysed | N/A: study protocol contains no results | |
|  |  | (b) Give reasons for non-participation at each stage | N/A: study protocol contains no results | |
|  |  | (c) Consider use of a flow diagram | Page 7 (sampling; Figure 2 reference) and N/A: study protocol contains no results | |
| Descriptive data | 14* | (a) Give characteristics of study participants (eg demographic, clinical, social) and information on exposures and potential confounders | N/A: study protocol contains no results | |
|  |  | (b) Indicate number of participants with missing data for each variable of interest | N/A: study protocol contains no results | |
|  |  | (c) Summarise follow-up time (eg, average and total amount) | N/A: study protocol contains no results | |
| Outcome data | 15* | Report numbers of outcome events or summary measures over time | N/A: study protocol contains no results | |
| Main results | 16 | (*a*) Give unadjusted estimates and, if applicable, confounder-adjusted estimates and their precision (eg, 95% confidence interval). Make clear which confounders were adjusted for and why they were included | N/A: study protocol contains no results | |
|  |  | (*b*) Report category boundaries when continuous variables were categorized | N/A: study protocol contains no results | |
|  |  | (*c*) If relevant, consider translating estimates of relative risk into absolute risk for a meaningful time period | N/A: study protocol contains no results | |
| Other analyses | 17 | Report other analyses done—eg analyses of subgroups and interactions, and sensitivity analyses | N/A: study protocol contains no results | |
| Discussion | | |  | |
| Key results | 18 | Summarise key results with reference to study objectives | N/A: study protocol contains no results | |
| Limitations | 19 | Discuss limitations of the study, taking into account sources of potential bias or imprecision. Discuss both direction and magnitude of any potential bias | Page 1 (summary) and pages 12–13 (discussion) | |
| Interpretation | 20 | Give a cautious overall interpretation of results considering objectives, limitations, multiplicity of analyses, results from similar studies, and other relevant evidence | Pages 12–13 and N/A: study protocol contains no results | |
| Generalisability | 21 | Discuss the generalisability (external validity) of the study results | Page 5 (case mix) and pages 12–13 (discussion) | |
| Other information | | |  | |
| Funding | 22 | Give the source of funding and the role of the funders for the present study and, if applicable, for the original study on which the present article is based | Page 14 | |

*Give information separately for exposed and unexposed groups.

**Note:** An Explanation and Elaboration article discusses each checklist item and gives methodological background and published examples of transparent reporting. The STROBE checklist is best used in conjunction with this article (freely available on the Web sites of PLoS Medicine at http://www.plosmedicine.org/, Annals of Internal Medicine at http://www.annals.org/, and Epidemiology at http://www.epidem.com/). Information on the STROBE Initiative is available at http://www.strobe-statement.org.
