## Supplemental File 7 for "Evaluating large language models for clinical decision support in resource-constrained settings: protocol for a multicountry prospective observational platform study with a primary healthcare use case (silentMOOVE)"

### TRIPOD+LLM Checklist

| Section / Topic | Item Number | Checklist Item | Research Design | LLM Task | Reported on Page |
|---|---|---|---|---|---|
| **Abstract** | | | | | |
| **Title** | 2a | Identify the study as developing, fine-tuning, and/or evaluating the performance of an LLM, specifying the task, the target population, and the outcome to be predicted. | All | All | Title page (unnumbered title lines) |
| **Abstract** | 2b | Provide a brief explanation of the healthcare context, use case and rationale for developing or evaluating the performance of an LLM. | E,H | All | Page 1, lines 3–9 |
| **Objectives** | 2c | Specify the study objectives, including whether the study describes LLMs development, tuning, and/or evaluation | All | All | Page 1, lines 6–9 and 19–21 |
| **Methods** | 2d | Describe the key elements of the study setting. | All | All | Page 1, lines 11–14 |
| | 2e | Detail all data used in the study, specify data splits and any selective use of data. | M,D,E | All | Page 1, lines 13–19 |
| | 2f | Specify the name and version of LLM used. | All | All | N/A: protocol is LLM agnostic |
| | 2g | Briefly summarize the LLM-building steps, including any fine-tuning, reward modeling, reinforcement learning with human feedback (RLHF), etc. | M,D | All | Not Required |
| | 2h | Describe the specific tasks performed by the LLMs (e.g., medical QA, summarization, extraction), highlighting key inputs and outputs used in the final LLM. | All | All | Page 1, lines 15–18 |
| | 2i | Specify the evaluation datasets/populations used, including the endpoint evaluated, and detail whether this information was held out during training/tuning where relevant, and what measure(s) were used to evaluate LLM performance. | All | All | Page 1, lines 13–20 |
| **Results** | 2j | Give an overall report and interpretation of the main results. | All | All | N/A: study protocol |
| **Discussion** | 2k | Explicitly state any broader implications or concerns that have arisen in light of these results. | All | All | N/A: results of the planned analysis (pages 9–10, lines 282–335) will be reported in a subsequent publication. |

| Section / Topic | Item Number | Checklist Item | Research Design | LLM Task | Reported on Page |
| --- | --- | --- | --- | --- | --- |
| **Other** | 2l | Give the registration number and name of the registry or repository (if relevant). | H | All | N/A |
| **Introduction** | | | | | |
| **Background** | 3a | Explain the healthcare context / use case (e.g., administrative, diagnostic, therapeutic, clinical workflow) and rationale for developing or evaluating the LLM, including references to existing approaches and models. | All | All | Pages 2–3, lines 43–84 |
| | 3b | Describe the target population and the intended use of the LLM in the context of the care pathway, including its intended users in current gold standard practices (e.g., healthcare professionals, patients, public, or administrators). | E,H | All | Page 2, lines 67–75; pages 4–5, lines 126–144 |
| **Objectives** | 4 | Specify the study objectives, including whether the study describes the initial development, fine-tuning, or validation of an LLM (or multiple stages). | All | All | Page 4, lines 110–125 |
| **Methods** | | | | | |

| Section / Topic | Item Number | Checklist Item | Research Design | LLM Task | Reported on Page |
|---|---|---|---|---|---|
| **Data** | 5a | Describe the sources of data separately for the training, tuning, and/or evaluation datasets and the rationale for using these data (e.g., web corpora, clinical research/trial data, EHR data). | All | All | Pages 5–6, lines 170–189; page 6, lines 197–210 |
| | 5b | Describe the relevant data points and provide a quantitative and qualitative description of their distribution and other relevant descriptors of the dataset (e.g., source, languages, countries of origin) | All | All | Pages 4–5, lines 126–169; Table 2 (page 21) |
| | 5c | Specifically state the date of the oldest and newest item of text used in the development process (training, fine-tuning, reward modeling) and in the evaluation datasets. | M,D,E,H | All | Page 3, lines 105–109 |
| | 5d | Describe any data pre-processing and quality checking, including whether this was similar across text corpora, institutions, and relevant sociodemographic groups. | All | All | Page 6, lines 197–210; page 7, lines 215–219; page 11, lines 362–373 |
| | 5e | Describe how missing and imbalanced data were handled and provide reasons for omitting any data. | M,D,E | All | Page 10, lines 323–335 |

| Section / Topic | Item Number | Checklist Item | Research Design | LLM Task | Reported on Page |
| --- | --- | --- | --- | --- | --- |
| **Analytical Methods** | 6a | Report the LLM name, version, and last date of training or use during inference. | All | All | Page 6, lines 190–210; online supplemental file 1 |
| | 6b | Specify the type of LLM architecture, and LLM building steps, including any hyperparameter tuning (e.g., temperature, length limits, penalties), prompt engineering, and any inference settings (e.g., seed, temperature, max token length) as relevant. | M,D,E | All | N/A: protocol is LLM agnostic |
| | 6c | Report details of LLM development process from text input to outcome generation, such as training, fine-tuning procedures, and alignment strategy (e.g., reinforcement learning, direct preference optimization, etc.) and alignment goals (e.g., helpfulness, honesty, harmlessness, etc.). | M,D | All | Not Required |
| | 6d | Specify the initial and post-processed output of the LLM (e.g., probabilities, classification, unstructured text). | All | All | Page 6, lines 197–210 (evaluated LLMs); page 8, lines 247–258 (LaJs) |
| | 6e | Provide details and rationale for any classification and how the probabilities were determined and thresholds identified. | All | C,OF | Not Required |
| | 6f | Include metrics that capture the quality of generative outputs, such as consistency, relevance, and accuracy, compared to gold standards. | All | QA,IR,DG,SS,MT | Page 4, lines 110–122; Table 1 (page 20); page 8, lines 243–254; page 10, lines 318–321 |
| | 6g | Report the outcome metrics' relevance to downstream task at deployment time and correlation of metric to human evaluation of the text for the intended use. | E,H | All | Page 4, lines 110–125; page 8, lines 243–246; page 10, lines 318–321 |

| Section / Topic | Item Number | Checklist Item | Research Design | LLM Task | Reported on Page |
| --- | --- | --- | --- | --- | --- |
| **LLM Output** | 7a | Clearly define the outcome, how the LLM predictions were calculated (e.g., formula, code, object, API), and evaluation metrics. | E,H | All | Page 4, lines 110–122; page 6, lines 197–210; Table 1 (page 20) |
| | 7b | If outcome assessment requires subjective interpretation, describe the qualifications of the assessors, any instructions provided, relevant information on demographics of the assessors, and inter-assessor agreement. | All | All | Page 7, lines 220–231; page 10, lines 318–321. Assessor demographics will be reported in a subsequent publication. |
| | 7c | Specify how performance was compared to other LLMs, humans, and other benchmarks or standards. | All | All | Page 7, lines 215–240; pages 9–10, lines 282–322 |
| **Annotation** | 8a | If annotation was done, report how text was labeled, including providing specific annotation guidelines with examples. | All | All | Page 4, lines 110–114; page 7, lines 215–229; Table 1 (page 20) |
| | 8b | If annotation was done, report how many annotators labeled the dataset(s), including the proportion of data in each dataset that were annotated by more than 1 annotator. | All | All | Page 7, lines 220–240. Numbers of annotators will be reported in the results paper; each plan receives two independent expert ratings (lines 228–231). |
| | 8c | If annotation was done, provide information on the background and experience of the annotators, and the inter-annotator agreement. | All | All | Page 7, lines 220–227; page 10, lines 318–321. Numbers of annotators will be reported in the results paper. |
| **Prompting** | 9a | If research involved prompting LLMs, provide details on the processes used during prompt design, curation, and selection. | All | All | Page 6, lines 204–210 (evaluated LLMs); page 8, lines 247–258 and online supplemental file 5 (LaJs) |
| | 9b | If research involved prompting LLMs, report what data were used to develop the prompts. | All | All | Page 6, lines 204–210 (evaluated LLMs); page 8, lines 247–258 and online supplemental file 5 (LaJs) |

| Section / Topic | Item Number | Checklist Item | Research Design | LLM Task | Reported on Page |
| --- | --- | --- | --- | --- | --- |
| **Summarization** | 10 | Describe any preprocessing of the data before summarization. | All | SS | Not Required |
| **Instruction Tuning / Alignment** | 11 | If instruction tuning/alignment strategies were used, what were the instructions and interface used for evaluation, and what were the characteristics of the populations doing evaluation? | M,D | All | Not Required |
| **Compute** | 12 | Report compute, or proxies thereof (e.g., time on what and how many machines, cost on what and how many machines, inference time, floating-point operations per second (FLOPs)), required to carry out methods. | M,D,E | All | N/A because it is a study protocol: compute used will be reported in results paper |
| **Ethics Approval** | 13 | Name the institutional research board or ethics committee that approved the study and describe the participant-informed consent or the ethics committee waiver of informed consent. | All | All | Page 1, lines 23–27; page 5, lines 145–152; page 11, lines 351–354; pages 13–14, lines 431–449 |

| Section / Topic | Item Number | Checklist Item | Research Design | LLM Task | Reported on Page |
|---|---|---|---|---|---|
| **Open Science** | 14a | Give the source of funding and the role of the funders for the present study. | All | All | Page 14, lines 467–471 |
| | 14b | Declare any conflicts of interest and financial disclosures for all authors. | All | All | Page 15, lines 472–473 |
| | 14c | Indicate where the study protocol can be accessed or state that a protocol was not prepared. | H | All | This manuscript itself is a study protocol and Online supplemental file 2: Approved silentMOOVE core protocol and Online supplemental file 3: Approved silentMOOVE use case appendix for Primary Healthcare (PHC) |
| | 14d | Provide registration information for the study, including register name and registration number, or state that the study was not registered. | H | All | Page 1, lines 28–30 |
| | 14e | Provide details of the availability of the study data. | All | All | N/A: will be made available in results paper |
| | 14f | Provide details of the availability of the code to reproduce the study results. | All | All | Page 14, lines 450–454; online supplemental file 1 |
| **Public Involvement** | 15 | Provide details of any patient and public involvement during the design, conduct, reporting, interpretation, or dissemination of the study or state no involvement. | H | All | Page 12, lines 374–377 |
| **Results** | | | | | |

| Section / Topic | Item Number | Checklist Item | Research Design | LLM Task | Reported on Page |
| --- | --- | --- | --- | --- | --- |
| **Participants** | 16a | When using patient/EHR data, describe the flow of text/EHR/patient data through the study, including the number of documents/questions/participants with and without the outcome/label and follow-up time. | E,H | All | N/A: this is a study protocol. Results will be reported in a subsequent publication. |
| | 16b | When using patient/EHR data, report the characteristics overall and, for each data source or setting, and for development/evaluation splits, including the key dates, key predictors, and sample size. | E,H | All | N/A: this is a study protocol. Results will be reported in a subsequent publication. |
| | 16c | For LLM evaluation, show a comparison of the distribution of important predictors between development and evaluation data. | E,H | All | N/A: this is a study protocol. Results will be reported in a subsequent publication. |
| | 16d | When using patient/EHR data, specify the number of participants and outcome events in each analysis (e.g., for LLM development, hyperparameter tuning, LLM evaluation). | E,H | All | N/A: this is a study protocol. Results will be reported in a subsequent publication. |
| **Performance** | 17 | Report LLM performance according to pre-specified metrics (see item 7a) and/or human evaluation (see item 7d). | All | All | N/A: this is a study protocol. Results will be reported in a subsequent publication. |
| **LLM Updating** | 18 | If applicable, report the results from any LLM updating, including the updated LLM and subsequent performance. | All | All | N/A: this is a study protocol. Results will be reported in a subsequent publication. |
| **Discussion** | | | | | |
| **Interpretation** | 19a | Give an overall interpretation of the main results, including issues of fairness in the context of the objectives and previous studies. | All | All | Pages 12–13, lines 378–430. Results will be reported in a subsequent publication; this is a study protocol. |
| **Limitations** | 19b | Discuss any limitations of the study and their effects on any biases, statistical uncertainty, and generalizability. | All | All | Pages 12–13, lines 404–425 |

| Section / Topic | Item Number | Checklist Item | Research Design | LLM Task | Reported on Page |
| --- | --- | --- | --- | --- | --- |
| **Usability of the LLM in context** | 19c | Describe any known challenges in using data for the specified task and domain context with reference to representation, missingness, harmonization, and bias. | E,H | All | Page 1, lines 38–41; page 5, lines 153–169; page 6, lines 197–210; page 10, lines 323–335; pages 12–13, lines 404–425 |
| | 19d | Define the intended use for the implementation under evaluation, including the intended input, end-user, level of autonomy/human oversight. | E,H | All | Page 6, lines 197–210 (input); pages 2–3, lines 67–84 and page 4, lines 126–134 (users); page 2, lines 67–73 and page 14, lines 443–445 (oversight) |
| | 19e | If applicable, describe how poor quality or unavailable input data should be assessed and handled when implementing the LLM, i.e., what is the usability of the LLM in the context of current clinical care. | E,H | All | Pages 12–13, lines 404–425; page 10, lines 323–335 |
| | 19f | If applicable, specify whether users will be required to interact in the handling of the input data or use of the LLM, and what level of expertise is required of users. | E,H | All | Page 4, lines 126–134; pages 5–6, lines 170–189; page 6, lines 204–210 |
| | 19g | Discuss any next steps for future research, with a specific view to applicability and generalizability of the LLM. | All | All | Page 13, lines 426–430 |
